# Predicting clinical trial outcomes by integrating multiscale biology and protocols with an adapted language model

**DOI:** 10.64898/2026.12.29.26371704

**Authors:** Rizwan Qureshi, Amgad Muneer, Aizan Zafar, Jia Wu

## Abstract

Predictors of clinical trial outcomes may vary by phase. We developed Murshid804 (Arabic for ‘guide’), an AI framework combining multiscale biology, trial protocols and an adapted language model, and evaluated it on 3,427 held-out records from 3,165 Trial Outcome Prediction trials. Before fitting the final integration layer, we excluded 106 validation records from trials used for language-model adaptation. Areas under the receiver operating characteristic curve (AUROCs) were 0.685, 0.748 and 0.823 in phases I, II and III, compared with 0.564, 0.646 and 0.721 for the HINT benchmark. In sequential comparisons, protocol features yielded the largest gains in phases I and II, whereas integrating the adapted language model yielded the largest gain in phase III (0.069), raising labelled failures among the 287 lowest-ranked records from 136 to 171. Additional target biology changed AUROC by −0.002 to 0.011. Registry revisions and operational reasons for halting trials limit extrapolation to decisions at trial design.

## Introduction

Most drugs that enter clinical trials never reach regulatory approval, and success rates vary widely across development phases and therapeutic areas^1,2^. A study may fail because the therapy is ineffective or unsafe, because recruitment stalls or because the trial design cannot resolve a genuine treatment effect^3^. Distinguishing among these failure modes matters when reviewing a clinical portfolio, yet it also complicates the interpretation of predictive models trained on a single binary success or failure label.

Biological evidence about a therapy spans multiple scales, from molecular structure to human populations^4^. At the chemical level, a compound’s structure governs its absorption, distribution, metabolism, excretion and toxicity (ADMET)^5^. Its protein targets determine which biological processes are perturbed, and protein language models now yield sequence representations that generalise across targets ^6^. Pathway and interaction databases situate those targets within cellular networks^7,8^, while curated safety annotations and population genetic constraint capture organ- and gene-level liabilities^9,10^. At the population scale, human genetic support for a target–indication pair is strongly associated with regulatory approval across drug programmes ^11–13^. Although that link is well established across development programmes, whether target biology adds predictive value for an individual clinical trial—once its drug structures, indication and eligibility criteria are already known—remains an open question.

Alongside biology, the trial protocol defines the conditions under which a therapy is actually tested. Study design, sponsorship and operational factors are closely linked to early termination and phase transition^14–17^, and many studies halt for reasons unrelated to biological efficacy, such as poor patient accrual ^18^. A promising compound can therefore fail inside an underpowered or poorly executed study, just as a weak biological hypothesis can be tested in an impeccably designed trial. Neither the biology of the drug nor the architecture of the study alone determines whether a trial succeeds^19^.

Computational methods have begun to bring these sources together. HINT linked drug molecules, diseases and eligibility criteria inside a hierarchical interaction network and introduced the Trial Outcome Prediction (TOP) benchmark ^20^. Subsequent studies encoded trial documents with language models^21–23^, paired target selection with trial design^24^, incorporated uncertainty estimates ^25^ and expanded or reviewed evaluation benchmarks ^26–28^. Yet comparing complete end-to-end systems leaves three practical questions open: how much each source of evidence adds once the others are already present, whether those contributions shift across development phases and whether gains in global discrimination such as the area under the receiver operating characteristic curve (AUROC) yield better-calibrated probabilities or meaningfully alter which trials sit at the top and bottom of a ranking. In practice, a committee with the capacity to review a quarter of its portfolio needs to know which trials enter or leave that shortlist, and a predicted probability supports threshold-based decisions only when it is well calibrated ^29^.

Here we introduce Murshid804 (“Arabic for guide”) a Multiscale Representation and Synthesis of Heterogeneous Evidence for Drug Trials), an integrated framework designed to disentangle these sources of evidence within each trial phase. Murshid804 brings together a protein-aware interaction network, a multiscale tabular ensemble and a language model adapted to structured trial dossiers. Rather than reporting aggregate discrimination alone, we evaluate how each added modality affects phase-specific ranking, probability calibration and the specific trials prioritised at fixed review capacities. To guard against retrospective artefacts, we also audit the link between benchmark labels and registry status, quantify sensitivity to mutable registry fields and explicit trial identifiers, and test a reduced pipeline against automated labels in a later 2021–2025 cohort. Together, these analyses reveal how the relative value of biology, protocol design and clinical text shifts across development phases while defining clear boundaries for retrospective outcome prediction.

## Results

### Murshid804 framework and study design

Murshid804 estimates the probability that a trial in a given phase receives a success label from information on its drugs, protein targets, indication and study protocol (Fig. 1a). Five biological scales characterise the therapy and its clinical context (Fig. 1b): scale 1 captures molecular structure and physicochemical properties; scale 2 encodes protein targets via sequence embeddings and training-set target success rates; scale 3 maps those targets onto cellular pathways and protein interaction networks; scale 4 quantifies organ-level safety liabilities and gene-level population constraint; and scale 5 integrates target–disease genetic evidence, tractability, ICD-10 disease categories and eligibility criteria. A separate protocol layer adds trial design, sponsorship and operational fields from ClinicalTrials.gov, kept distinct from the biological scales in all ablations.

**Figure 1.**
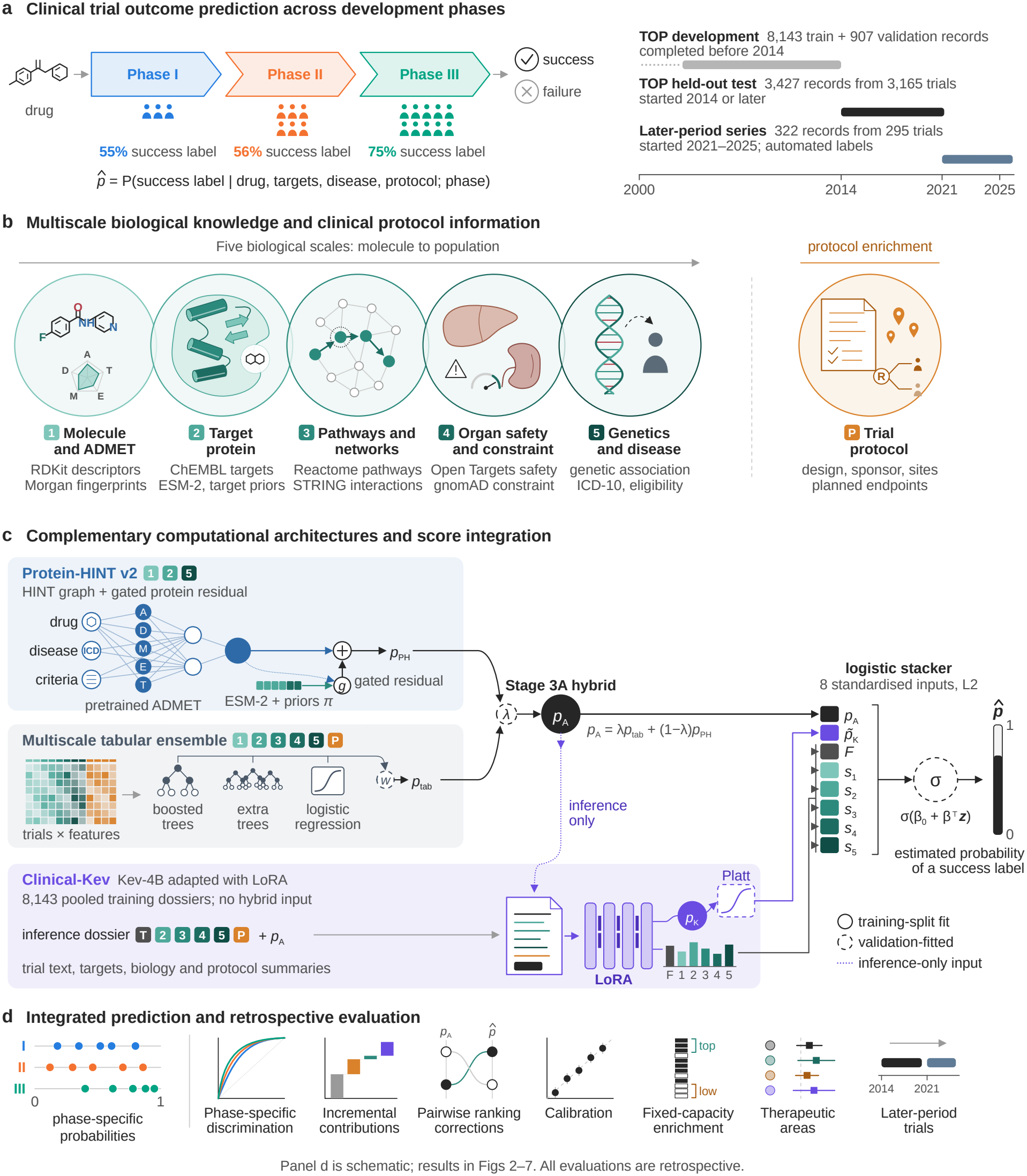
The Murshid804 framework. **a**, Phase-specific prediction of TOP success labels; percentages are test-split prevalence. Cohort counts distinguish phase records and unique trials. **b**, Five biological scales and a separate protocol layer. Biological artwork is conceptual. **c**, Protein-HINT v2 augments the HINT logit with a gated protein residual tanh(*α*)*g*(0.25 + 0.75*µ*)*δ*, followed by temperature scaling and seed averaging (Methods). The tabular ensemble combines three learners; its probability is blended with Protein-HINT using tabular weights *λ* = 0.74, 1.00, 0.54 across phases I–III. The hybrid *p*_A_ enters the stacker directly and the Clinical-Kev dossier at inference only. The eight standardised stack inputs are *p*_A_, the Platt-scaled language-model probability *p̃*_K_, feasibility *F* and scale scores 1–5. Chips indicate information sources (T, trial text and identifiers). **d**, Schematic evaluation dimensions; results in Figs 2–7. The later evaluation used a reduced, refitted pipeline. ADMET, absorption, distribution, metabolism, excretion and toxicity; ESM-2, evolutionary scale model 2; LoRA, low-rank adaptation; TOP, Trial Outcome Prediction.

Three complementary architectures process these representations in distinct ways (Fig. 1c). First, Protein-HINT v2 augments the HINT interaction graph with a gated protein residual, allowing target information to refine the network’s assessment of the drug, ICD-10 disease hierarchy and eligibility criteria. Second, a multiscale tabular ensemble learns from engineered features spanning all five biological scales and the protocol layer; blending its output with Protein-HINT v2 using validation-fitted weights yields the Stage 3A hybrid probability *p*_A_. Third, *p*_A_ feeds into the final stage via two paths—directly as an input feature and as structured context inside the inference dossier read by Clinical-Kev, a version of the Kev-4B decision model adapted to trial outcomes with low-rank adaptation (LoRA) ^30^. Clinical-Kev outputs a success probability *p*_K_, an overall feasibility score *F* and five scale-level scores *s*_1_ *,…,s*_5_, which a logistic stacker combines with *p*_A_ and the Platt-scaled probability *p̃*_K_ to produce the final probability *p̂*. Because language-model adaptation pooled training records across phases, 106 validation records shared a trial identifier and label with a training record from another phase. Excluding these records when refitting language-model calibration, scalar fusion and the stacker left 75, 395 and 331 unexposed validation records in phases I–III; we report this refit as our primary analysis alongside the original unfiltered stack, both built on the same upstream hybrid scores (Supplementary Note 4).

The TOP test splits comprise 627 phase I, 1,654 phase II and 1,146 phase III records, of which 55.3%, 55.5% and 75.0% carry success labels (Table 1). Because combined-phase trials appear in two phase files, these 3,427 test records correspond to 3,165 unique trials, with complete label agreement across files. No test trial identifier appeared in any training or validation split, while the exact drug set had previously appeared in development data across phases for 10.2%, 14.0% and 13.3% of records in phases I, II and III. We additionally assembled a separate cohort of 322 phase records from 295 unique trials starting in 2021–2025 to examine later-period generalisation. All evaluations are retrospective, spanning the dimensions outlined in Fig. 1d and detailed in Figs 2–7.

**Figure 2.**
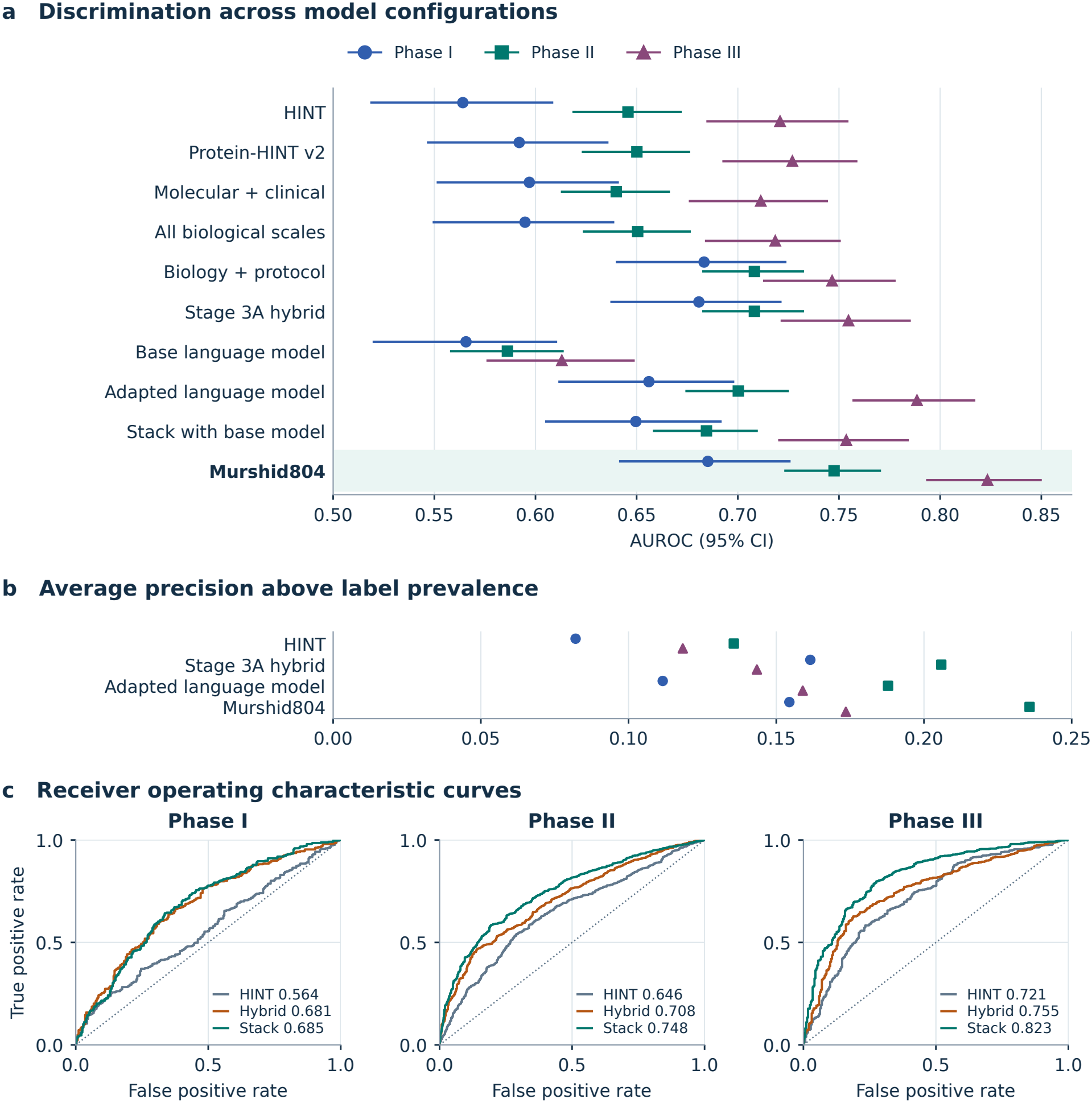
Discrimination across trial phases on identical TOP test records. **a**, AUROC with DeLong 95% confidence intervals for each model and phase. The shaded row shows the primary stack. **b**, Average precision minus outcome prevalence. **c**, Receiver operating characteristic curves for HINT, the Stage 3A hybrid and Murshid804 (stack). Legend values are AUROCs. Phase I, *n* = 627 records (347 successes); phase II, *n* = 1,654 (918); phase III, *n* = 1,146 (859).

**Figure 3.**
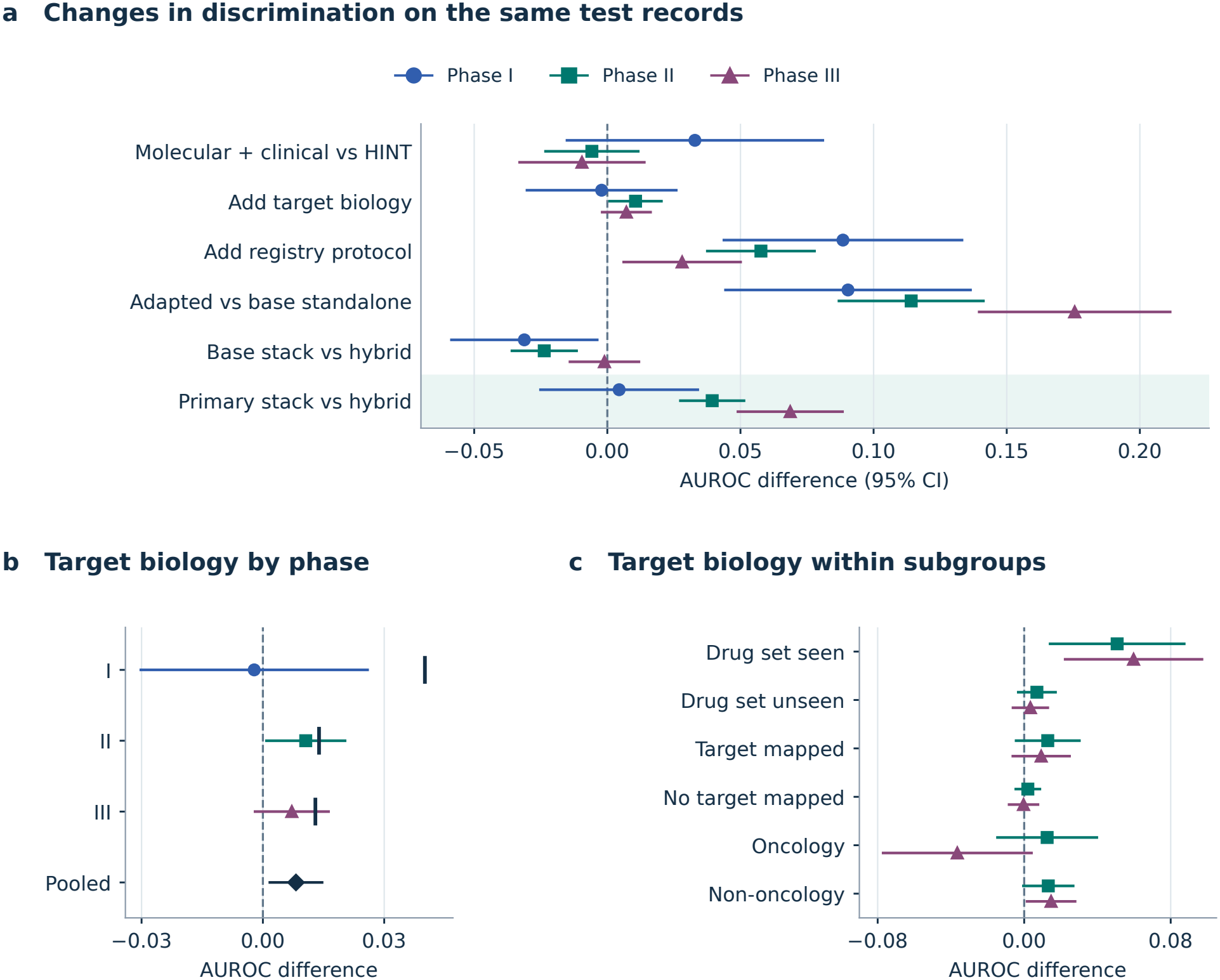
Changes in discrimination across model configurations. **a**, Paired AUROC differences with pointwise 95% DeLong intervals. The first contrast compares the molecular and clinical model with HINT. The next two add target biology and then protocol information. The standalone comparison contrasts adapted and base models. The last two compare the original base-model stack and the primary adapted stack with the same hybrid. Supplementary Table 2 reports the original 36 contrasts and their Holm adjustment. **b**, Target-biology increment by phase and exploratory inverse-variance pooled estimate. Vertical ticks indicate the difference detectable with 80% power. **c**, Exploratory increments in phases II and III by prior drug-set occurrence within phase, target mapping and oncology status.

**Figure 4.**
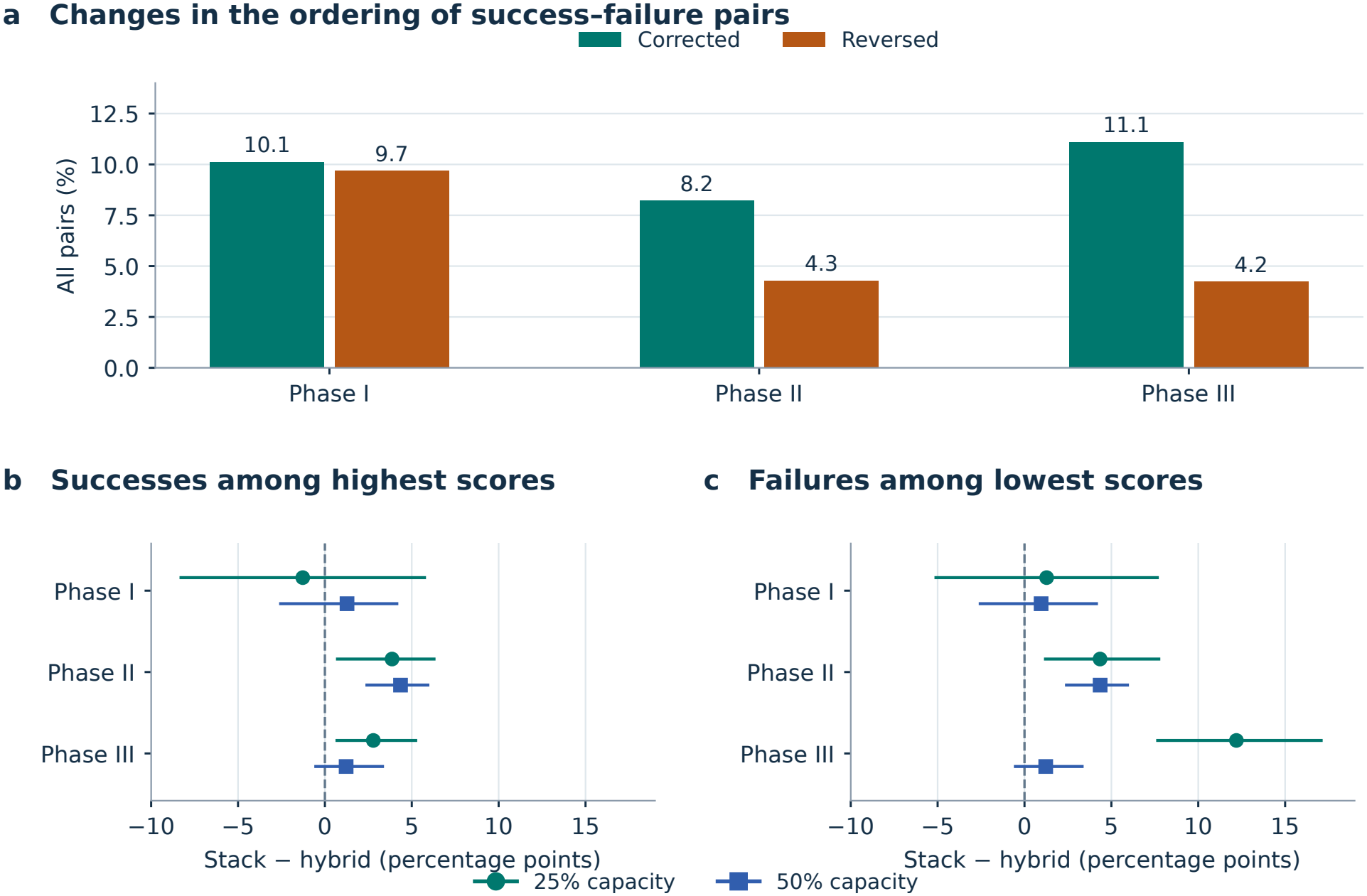
How stacking changes pairwise ranking and selection at fixed capacity (post hoc). **a**, Percentage of all success–failure pairs in each phase that are incorrectly ordered by the hybrid and corrected by the stack (teal) or correctly ordered by the hybrid and reversed by the stack (ochre). Ties contribute half credit to AUROC but are not included in the two displayed transition counts. The denominators are 97,160, 675,648 and 246,533 pairs; pairs are not independent observations. **b,c**, Difference between stack and hybrid in the proportion of labelled successes among the highest scores (b) and labelled failures among the lowest scores (c) at fixed 25% and 50% capacities (phase III: 287 and 573 records). Circles and squares show the respective capacities. Horizontal lines are unadjusted 95% percentile intervals from 2,000 paired within-phase bootstrap resamples. Dashed lines mark no difference. Test record counts: phase I, 627; phase II, 1,654; phase III, 1,146. These are exploratory comparisons using the existing held-out scores and are distinct from the matched 289-record comparison in Fig. 5.

**Figure 5.**
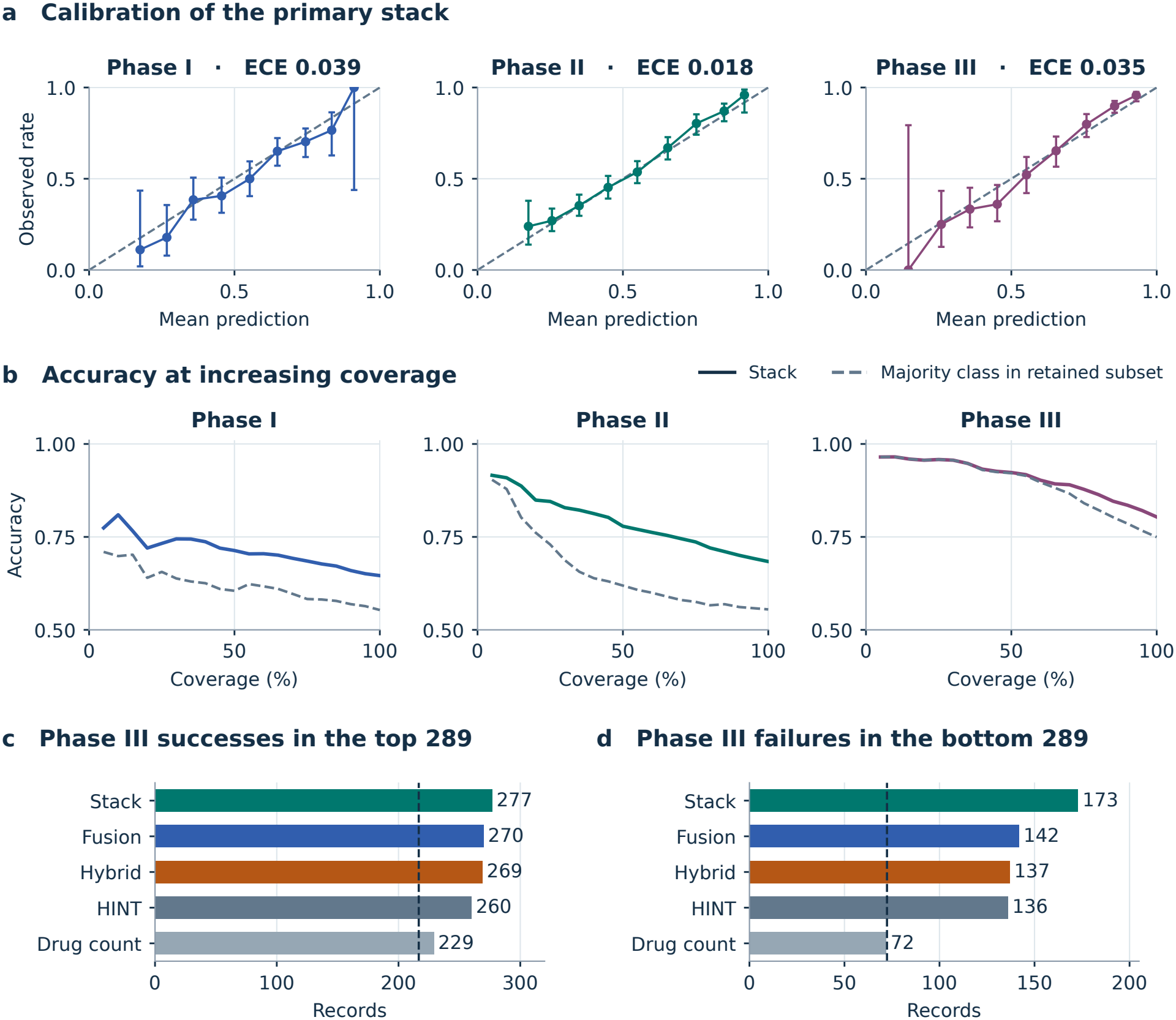
Calibration and confidence-based selection. **a**, Primary-stack reliability in ten equal-width bins, with Wilson 95% intervals. Empty bins are omitted. The diagonal denotes perfect calibration. ECE, expected calibration error. **b**, Accuracy (solid) and majority-class rate (dashed) in the same records retained by decreasing |*p̂* − 0.5|, in five-percentage-point increments. **c,d**, Labelled successes among the 289 highest-scored phase III records and failures among the 289 lowest-scored records per model. The dashed lines show expected counts under random selection. Fusion combines the hybrid with the recalibrated language-model probability. This post hoc analysis uses a different capacity from the 287 records in Fig. 4.

**Figure 6.**
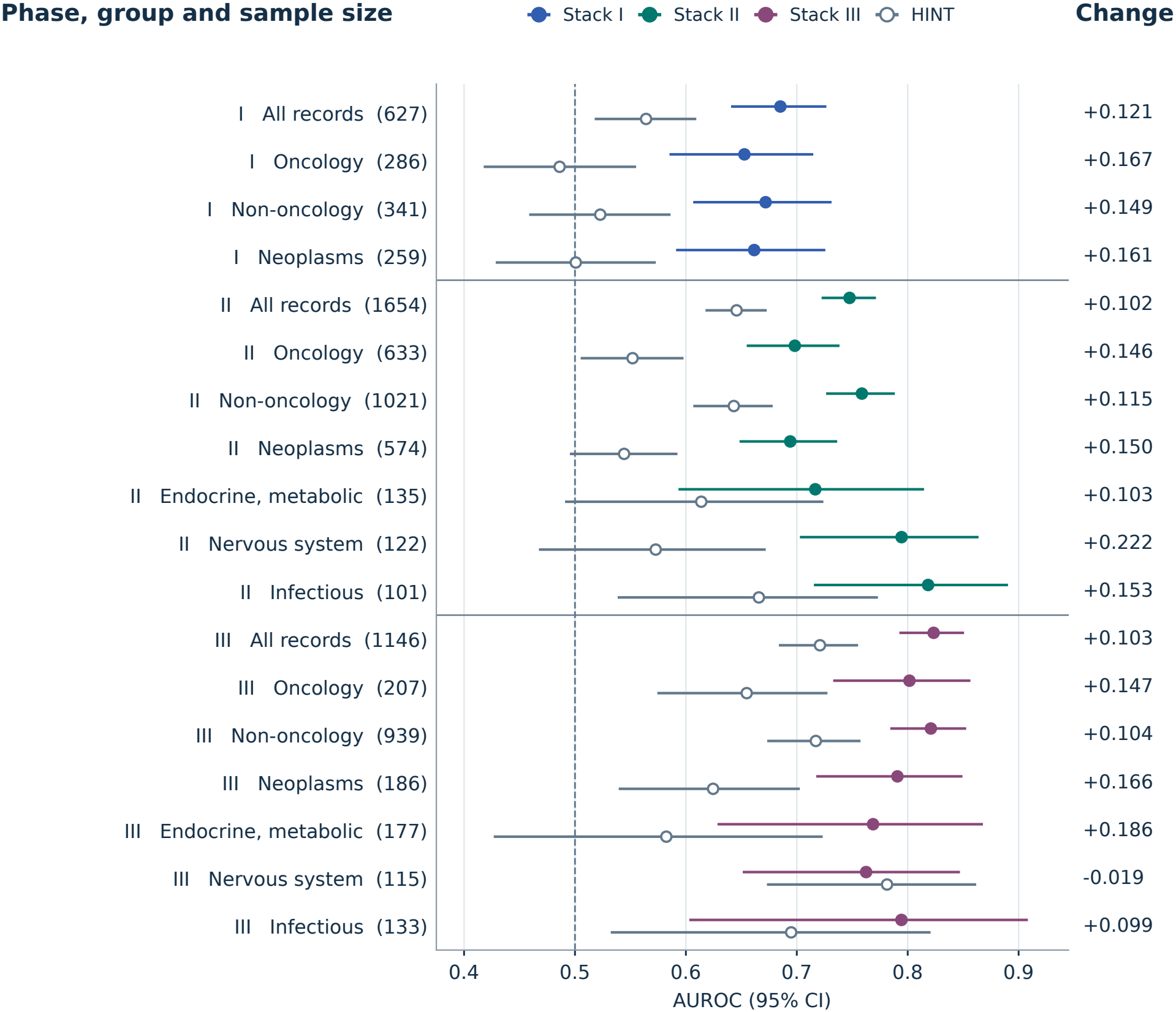
Discrimination across therapeutic areas (post hoc). AUROC (DeLong 95% CI) of Murshid804 (filled, phase colour) and HINT (open), and their descriptive difference (primary stack minus HINT), for all records, oncology (any ICD-10 code C00–D49), non-oncology, and each ICD-10 chapter (by first listed code) with at least 100 test records in a phase. Oncology and the first-code neoplasm chapter overlap and are not disjoint groups. *n*, test records.

**Figure 7.**
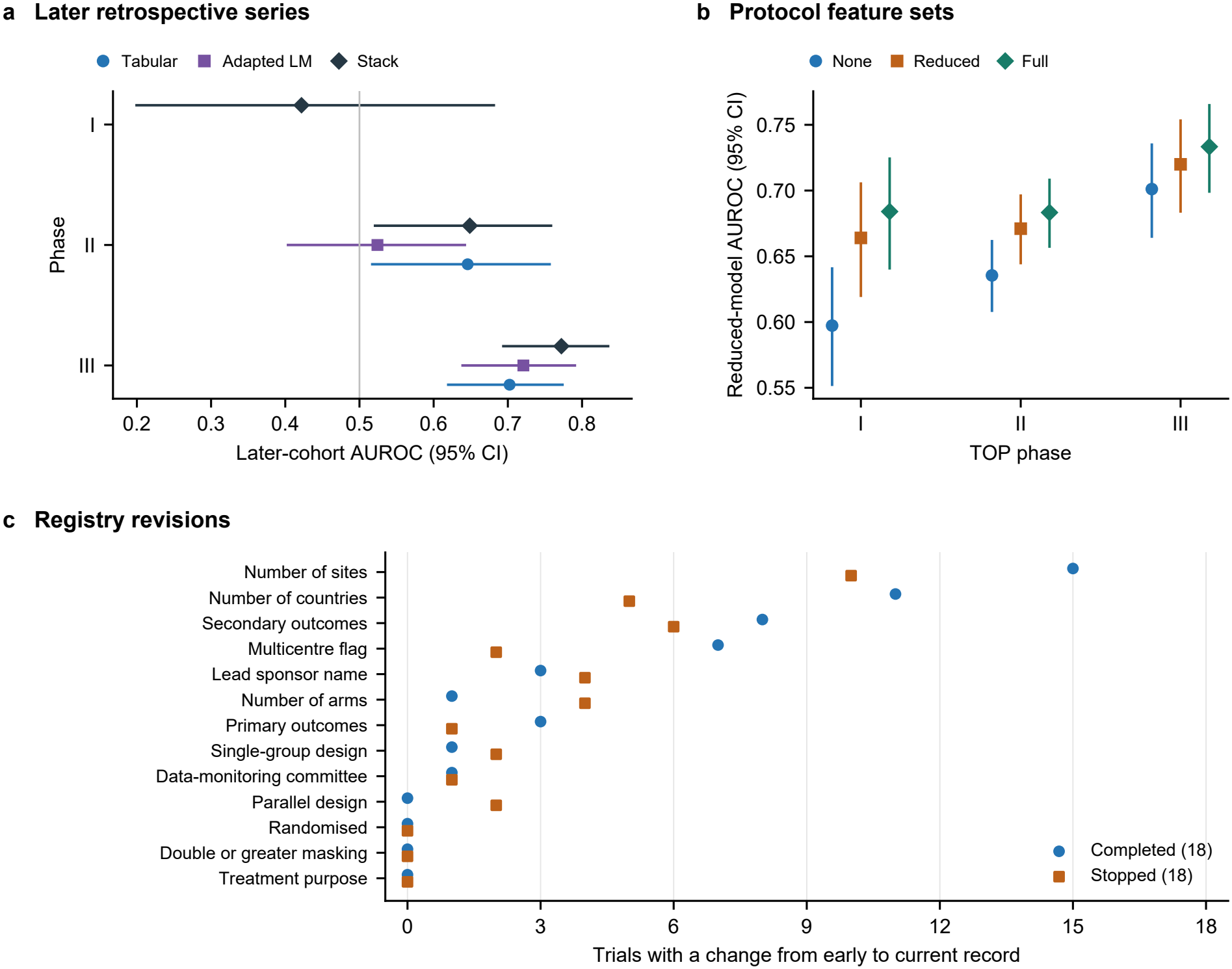
Later-period discrimination and sensitivity to registry inputs. **a**, AUROC with 95% DeLong intervals for the reduced system in the later retrospective cohort (phase I, 32 records with 8 successes; phase II, 119 with 32; phase III, 171 with 95). Only the stack is plotted for phase I. Four disputed labels yielded AUROCs of 0.314–0.564 in the fixed-score sensitivity analysis. **b**, TOP AUROC (95% CI) for the exploratory CPU tabular implementation with no protocol fields, 13 retained design fields or all 20 protocol fields; full-stack protocol and NCT-ID ablations (Configs A–D and B0) are reported in Table 3. **c**, Number of trials with a field change between early and current records, shown separately for 18 completed and 18 stopped trials. Of the 36 TOP test records, 27 had an early version dated by the recorded start; nine used post-start fallback versions. Panels b and c are exploratory and do not evaluate the later series.

**Table 1.**
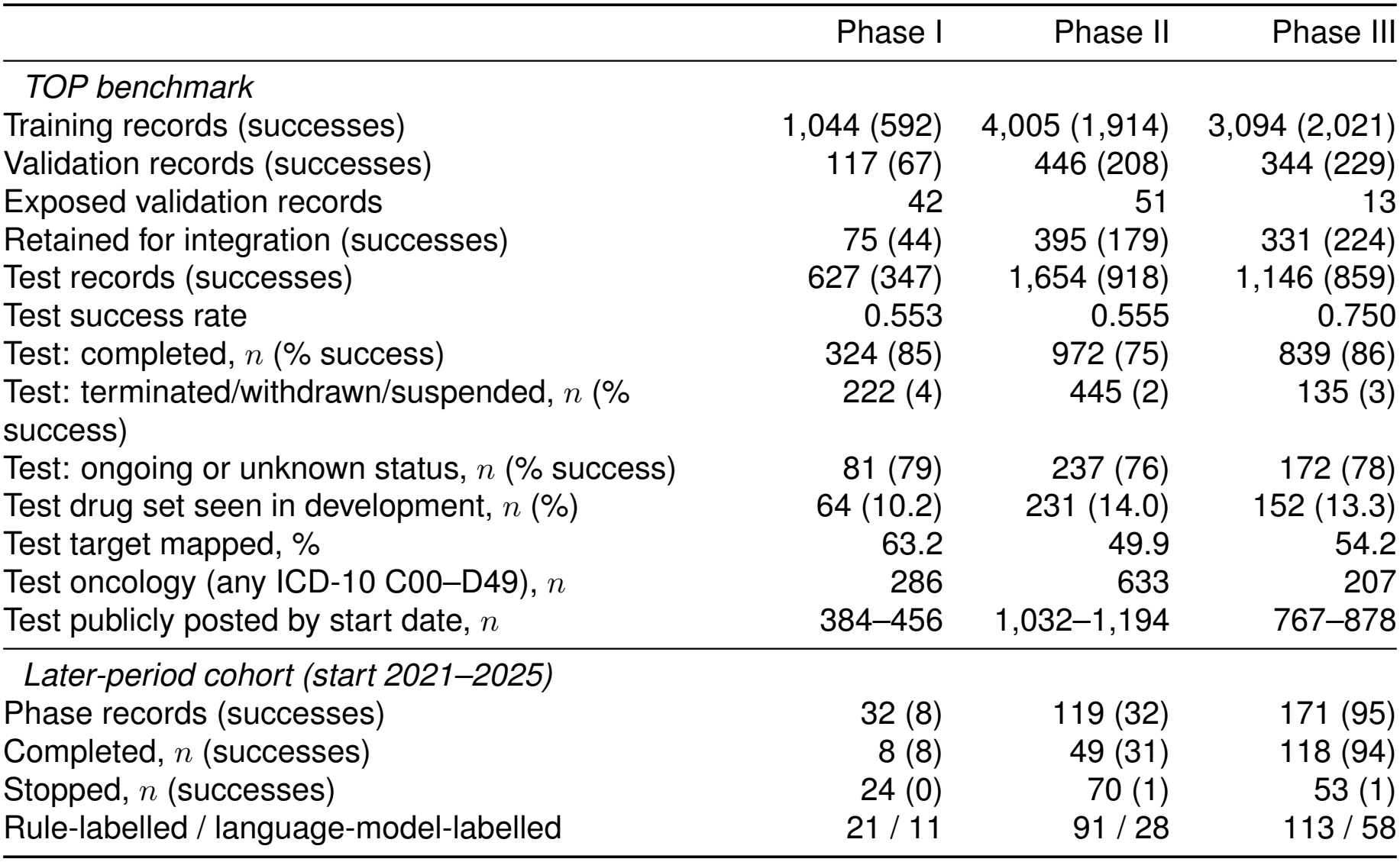
Cohorts. TOP counts are trial records per phase-specific split; the 3,427 test records correspond to 3,165 unique trials because trials registered as combined phases appear in two phase files. Status as of February 2021. Public posting by start date: records whose registry entry was first posted on or before the recorded start date, as a range reflecting start-date precision. Later-period labels were assigned by the two-tier labeller.

Notably, the reference outcome is a benchmark label rather than a directly adjudicated clinical endpoint. TOP derives labels from commercial outcome records and, for otherwise unlabelled trials, from registry stop reasons citing efficacy or accrual, although record-level provenance is not available (Methods). In a post hoc audit (Supplementary Fig. 9), benchmark labels tracked registry status closely: 85%, 75% and 86% of completed test trials were labelled successes across phases I–III, compared with only 4%, 2% and 3% of terminated, withdrawn or suspended trials. An ordinal status score—withheld from all models and used purely as an outcome-side diagnostic rather than a prediction-time comparator—separated labels with AUROCs of 0.875, 0.788 and 0.747. Even within completed trials alone, however, the primary Murshid804 stack retained substantial discrimination, achieving AUROCs of 0.626 (95% CI 0.542–0.703), 0.716 (0.679–0.749) and 0.803 (0.754–0.844) compared with 0.504, 0.617 and 0.704 for HINT (Supplementary Table 4). Because conditioning on trial completion selects on a post-start event and alters the evaluated cohort, overall discrimination reflects both separation across registry-status groups and ranking within them.

### Phase-specific predictive performance

Evaluated on identical test records, the primary Murshid804 stack achieved AUROCs of 0.685 (95% CI 0.642–0.725) in phase I, 0.748 (0.724–0.770) in phase II and 0.823 (0.794–0.850) in phase III (Fig. 2 and Table 2), outperforming released HINT predictions (0.564, 0.646 and 0.721) ^20^ by 0.121, 0.102 and 0.103, respectively. Average precision likewise rose from 0.635, 0.691 and 0.868 for HINT to 0.708, 0.791 and 0.923 for Murshid804. Excluding the 106 cross-phase-exposed validation records barely altered test performance relative to the unfiltered stack, shifting AUROC by-0.0087 (95% CI-0.0202 to 0.0027) in phase I,-0.0038 (-0.0058 to-0.0019) in phase II and-0.0005 (-0.0021 to 0.0010) in phase III (Supplementary Table 6).

**Table 2.** Performance on identical TOP test records. AUROC with 95% DeLong interval and Brier score by phase. ECE, expected calibration error. The primary stack excludes 106 exposed records from the integration fit. The unfiltered stack uses all validation records. In phase II the hybrid assigns weight 1.00 to the protocol-enriched tabular branch. Differences in the text use unrounded estimates. Supplementary Table 1 gives additional metrics.

| Model | Phase I | Phase II | Phase III |
|---|---|---|---|
| HINT | 0.564 (0.519–0.608)<br>Brier 0.247 | 0.646 (0.619–0.672)<br>Brier 0.233 | 0.721 (0.685–0.754)<br>Brier 0.168 |
| Protein-HINT v2 | 0.592 (0.547–0.636)<br>Brier 0.243 | 0.650 (0.623–0.676)<br>Brier 0.231 | 0.727 (0.693–0.759)<br>Brier 0.173 |
| Tabular, molecular + clinical | 0.597 (0.552–0.641)<br>Brier 0.243 | 0.640 (0.613–0.666)<br>Brier 0.233 | 0.711 (0.676–0.744)<br>Brier 0.176 |
| Tabular, all biological and clinical features | 0.595 (0.550–0.638)<br>Brier 0.242 | 0.651 (0.624–0.676)<br>Brier 0.231 | 0.718 (0.684–0.750)<br>Brier 0.175 |
| Tabular, + protocol layer | 0.683 (0.640–0.723)<br>Brier 0.223 | 0.708 (0.683–0.732)<br>Brier 0.216 | 0.747 (0.713–0.777)<br>Brier 0.164 |
| Stage 3A hybrid | 0.681 (0.638–0.721)<br>Brier 0.224 | 0.708 (0.683–0.732)<br>Brier 0.216 | 0.755 (0.722–0.785)<br>Brier 0.164 |
| Base language model, standalone | 0.566 (0.520–0.610)<br>Brier 0.272 | 0.586 (0.558–0.613)<br>Brier 0.271 | 0.613 (0.576–0.648)<br>Brier 0.184 |
| Adapted language model, standalone | 0.656 (0.612–0.698)<br>Brier 0.318 | 0.700 (0.675–0.725)<br>Brier 0.311 | 0.789 (0.757–0.817)<br>Brier 0.182 |
| Stack with base language model | 0.650 (0.605–0.691)<br>Brier 0.231 | 0.685 (0.659–0.709)<br>Brier 0.224 | 0.754 (0.721–0.784)<br>Brier 0.163 |
| **Murshid804**<br>**Primary refit** | **0.685 (0.642–0.725)**<br>Brier 0.222, ECE 0.039 | **0.748 (0.724–0.770)**<br>Brier 0.202, ECE 0.018 | **0.823 (0.794–0.850)**<br>Brier 0.138, ECE 0.035 |
| Murshid804 (unfiltered validation stack, archive) | 0.694 (0.651–0.734)<br>Brier 0.220, ECE 0.045 | 0.751 (0.727–0.774)<br>Brier 0.201, ECE 0.016 | 0.824 (0.794–0.850)<br>Brier 0.137, ECE 0.036 |

**Table 3.** Sensitivity to registry features and trial identifiers. First line per configuration, AUROC (95% DeLong CI). Second line, average precision, Brier score and expected calibration error. The integration layer used the filtered validation set throughout. B and D retained primary outcome count and sponsor history. B0 still included TOP eligibility text. The Methods section specifies the fields removed and models refitted.

|  | Configuration | Phase I | Phase II | Phase III |
|---|---|---|---|---|
| **A** | Full inputs | 0.685 (0.642–0.725)<br>0.708 / 0.222 / 0.039 | 0.748 (0.724–0.770)<br>0.791 / 0.202 / 0.018 | 0.823 (0.794–0.850)<br>0.923 / 0.138 / 0.035 |
| **B** | Restricted protocol | 0.679 (0.635–0.719)<br>0.704 / 0.225 / 0.031 | 0.736 (0.711–0.759)<br>0.784 / 0.207 / 0.028 | 0.810 (0.779–0.838)<br>0.916 / 0.142 / 0.035 |
| **C** | No dedicated NCT ID | 0.686 (0.643–0.727)<br>0.711 / 0.222 / 0.023 | 0.738 (0.713–0.761)<br>0.788 / 0.206 / 0.036 | 0.816 (0.786–0.843)<br>0.919 / 0.140 / 0.034 |
| **D** | Restrictions B and C | 0.673 (0.630–0.714)<br>0.703 / 0.226 / 0.035 | 0.725 (0.700–0.748)<br>0.781 / 0.211 / 0.048 | 0.805 (0.773–0.833)<br>0.913 / 0.144 / 0.027 |
| **B0** | No added protocol or ID | 0.630 (0.586–0.673)<br>0.664 / 0.241 / 0.075 | 0.673 (0.647–0.698)<br>0.736 / 0.226 / 0.044 | 0.775 (0.743–0.803)<br>0.908 / 0.157 / 0.042 |

Because clinical phases differ substantially in disease mix, study design and baseline success rate, pooling all test records inflates global discrimination by rewarding between-phase ordering: the pooled AUROC reached 0.779 (or 0.787 when retaining only each trial’s earliest phase), compared with a size-weighted within-phase mean of 0.762. We therefore treat phase-specific evaluations as primary throughout. In cluster-resampling sensitivity checks from the original analyses, accounting for related trials sharing drugs, sponsors or indications scaled standard errors by factors of 0.86 to 1.68 without altering these conclusions (Supplementary Fig. 6 and Supplementary Table 12).

### Protocol features added more discrimination than target biology in early phases

To pinpoint where the gains arose, we compared nested and adjacent models on identical test records (Fig. 3a; all 36 original contrasts with Holm adjustment in Supplementary Table 2). Neither the molecular-and-clinical tabular model nor Protein-HINT v2 used alone differed reliably from HINT: paired AUROC confidence intervals spanned zero in every phase for both the tabular baseline (differences 0.033,-0.006 and-0.010; all unadjusted *p >* 0.17) and Protein-HINT v2 (0.028, 0.004 and 0.006; *p* ≥ 0.056).

By contrast, adding the registry protocol layer to a tabular model already equipped with all five biological scales increased AUROC by 0.088 (95% CI 0.044–0.133) in phase I, 0.058 (0.038–0.078) in phase II and 0.028 (0.006–0.050) in phase III. Along the ordered model-building sequence—from molecular and clinical features through additional biology, protocol enrichment, hybrid blending and adapted stacking—protocol information produced the largest single increment in phases I and II; in phase III, the contrast was nominally significant (*p* = 0.012) but did not survive Holm adjustment across the 36 comparisons (adjusted *p* = 0.194).

Adding the target, pathway, safety and genetic scales on top of the molecular and clinical model yielded smaller changes:-0.002 (-0.030 to 0.026) in phase I, 0.011 (0.001 to 0.020) in phase II and 0.007 (-0.002 to 0.016) in phase III (Fig. 3b). Only the phase II gain reached nominal significance (*p* = 0.033), and none survived multiplicity adjustment across phases (phase II Holm-adjusted *p* = 0.098) or across the 36 original contrasts (adjusted *p* = 0.455); nor did any individual scale addition produce a consistent step change (Supplementary Fig. 1). These estimates do not, however, imply that target biology is uninformative. Exploratory power calculations from the observed standard errors showed that the smallest effects detectable at 80% power were 0.040, 0.014 and 0.013 in phases I–III, leaving only 11%, 52% and 58% power to detect a 0.01 gain. Moreover, the three phase estimates showed little heterogeneity (Cochran’s *Q* = 0.81, *p* = 0.67), and an exploratory pooled estimate was 0.008 (0.002–0.015), unchanged when clustering trials that appeared in two phases. Together, the data are compatible with a modest average biological gain that individual phases were underpowered to resolve—compounded by incomplete target coverage, as mapped protein targets were available for only 63.2%, 49.9% and 54.2% of test records.

Exploratory stratification further suggested that the biological increment was uneven across trial subgroups (Fig. 3c and Supplementary Fig. 7). In phases II and III, target-derived features added substantially more when the exact drug-name set had appeared in phase-specific training or validation records (0.051, 95% CI 0.014–0.087, *n* = 186; and 0.060, 0.022–0.097, *n* = 86) than when it had not (0.007 and 0.003). While this pattern is compatible with stronger benefit from prior drug-level information than from transferable biology, it does not isolate the underlying mechanism; because five to eight strata were examined per phase without multiplicity adjustment, these contrasts are hypothesis-generating.

### Incremental contribution of language-model integration

Stacking the domain-adapted language model with the Stage 3A hybrid shifted AUROC by 0.004 (95% CI-0.025 to 0.034) in phase I, 0.039 (0.027–0.051) in phase II and 0.069 (0.049–0.088) in phase III (Fig. 3a). Average precision followed the same phase gradient, edging down from 0.715 to 0.708 in phase I while climbing from 0.761 to 0.791 in phase II and from 0.893 to 0.923 in phase III. Domain adaptation was essential for these gains: standalone adaptation improved AUROC over the base language model by 0.090, 0.114 and 0.176 across phases I–III (Table 2), whereas stacking the unadapted base model with the hybrid offered no benefit (AUROC differences-0.031,-0.024 and-0.001). Because the stacked configurations vary in both model weights and dossier context, however, this comparison cannot separately isolate the contributions of fine-tuning, the Stage 3A probability provided in the dossier or the six language-model rubric scores (*F* and *s*_1_*,…,s*_5_).

### Pairwise ranking changes and fixed-capacity prioritisation

A net gain in AUROC can arise either from many corrections partly offset by new errors or from fewer, more consistent shifts. To distinguish these patterns, we compared the ordering of every labelled success–failure pair before and after stacking (Fig. 4a and Supplementary Table 14). In phase I, the primary stack corrected 9,837 of 97,160 pairs (10.1%) but reversed 9,406 (9.7%), leaving gains and reversals nearly balanced. In phase II, it corrected 55,579 of 675,648 pairs (8.2%) and reversed 28,970 (4.3%), and in phase III it corrected 27,378 of 246,533 pairs (11.1%) against 10,445 reversals (4.2%)—a 2.6-fold margin. Accounting for ties with half credit recovered the phase-specific AUROC increments exactly; because individual trials contribute to multiple pairs, these counts are descriptive.

At fixed review capacities, selecting likely successes and flagging likely failures yielded distinct gains (Fig. 4b,c). Within the highest-scored quarter of trials, stacking changed the proportion of labelled successes relative to the Stage 3A hybrid by −1.3, 3.9 and 2.8 percentage points across phases I–III, whereas within the lowest-scored quarter it raised the proportion of labelled failures by 1.3, 4.3 and 12.2 percentage points. In phase III, 171 of the 287 lowest-scored records (59.6%) under the stack were labelled failures, compared with 136 of 287 (47.4%) under the hybrid (difference 12.2 percentage points, paired bootstrap 95% CI 7.7–17.1). At 50% capacity this contrast narrowed to 1.2 percentage points (-0.5 to 3.3); all capacity intervals are exploratory and unadjusted for multiplicity (Supplementary Table 14).

### Calibration and confidence-based selection

Primary-stack calibration slopes were 0.96, 1.05 and 1.28 across phases I–III, indicating well-calibrated probabilities in phases I and II and modest under-dispersion of predicted log odds in phase III (Fig. 5a and Supplementary Table 1). Expected calibration errors were 0.039, 0.018 and 0.035, and Brier scores were 0.222, 0.202 and 0.138—substantially below prevalence-only baselines of 0.247, 0.247 and 0.188—with only slight Brier increases after excluding exposed validation records (Table 2).

Evaluating predictions by confidence (|2*p̂* - 1|) highlighted both why accuracy alone can mislead and where residual errors concentrate (Fig. 5b). At the high-confidence end, the most confident half of phase II trials (*n* = 827) reached 77.9% accuracy versus a 61.9% subset majority-class rate while retaining 322 predicted failures. In phase III, however, the most confident half (*n* = 573) predicted only one failure (92.3% accuracy versus 92.1% majority class), and at |2*p̂* - 1| ≥ 0.8 all 255 retained records were predicted successes, so always predicting success reproduced the same 95.7% accuracy (244/255). At the opposite, low-confidence end (*τ* = 0.3), 1,322 of 3,427 test records (38.6%) fell within the borderline band, where within-band AUROC dropped to 0.612, 0.613 and 0.604 and accuracy fell to 57.5%, 58.0% and 57.5% (against within-band majority-class rates of 50.3%, 51.6% and 53.1%, compared with 71.8%, 76.5% and 87.6% accuracy on the confident complement). Pairs involving at least one borderline record accounted for 71.2%, 70.8% and 48.3% of all pairwise reversals across phases I–III, and in phase I reversals outnumbered corrections inside the borderline band (13.2% versus 12.6%). Routing only this low-confidence subset to deeper inference would therefore capture the majority of ranking reversals at 38.6% of full-corpus compute, defining a concrete target for future selective reasoning methods (Supplementary Table 15).

Finally, a separate post hoc comparison ranked all models at a matched capacity of 289 phase III records at each tail (Fig. 5c,d). Among the 289 highest-scored records, the stack captured 277 labelled successes, ahead of scalar fusion (270), the Stage 3A hybrid (269), HINT (260) and a drug-count prior (229), exceeding scalar fusion by 2.42 percentage points (paired bootstrap 95% CI 0.35–4.50). Among the 289 lowest-scored records, the stack captured 173 labelled failures compared with 142 for scalar fusion. These figures reflect retrospective enrichment; whether acting on such rankings would improve real-world portfolio decisions remains to be tested prospectively (Supplementary Fig. 11).

### Therapeutic areas and biological generalisation

Across therapeutic areas, Murshid804 reached AUROCs of 0.653, 0.698 and 0.802 in oncology (defined by any ICD-10 code in C00–D49) versus 0.672, 0.759 and 0.821 outside oncology across phases I–III (Fig. 6 and Supplementary Table 13), substantially exceeding HINT in oncology (0.486, 0.552 and 0.655). Across first-listed diagnostic chapters with at least 100 records per phase, the primary stack achieved higher point estimates than HINT in every group except phase III nervous system trials (0.762 versus 0.781), although subgroup confidence intervals were wide.

The marginal contribution of target-derived features also diverged by disease area. In phase III oncology trials, adding target biology to the molecular and clinical comparator yielded a difference of -0.037 (95% CI -0.077 to 0.004; *n* = 207), whereas outside oncology it increased AUROC by 0.015 (0.002–0.028; interaction interval -0.094 to -0.008; exploratory; Fig. 3c). This contrast cannot separate the roles of target coverage, treatment modality and label composition.

To test generalisation to novel interventions, a separate exploratory analysis defined novelty by the absence of any shared drug structure or mapped protein identifier across all development phases. Adding target-derived features raised AUROC from 0.443 to 0.565 among 54 phase II records with unseen targets (difference 0.122, unadjusted 95% CI 0.001–0.244), whereas the pooled difference across all 112 unseen-target records was 0.007 (-0.049 to 0.064). Conversely, among 48 phase I records with unseen drug structures, AUROC declined from 0.572 to 0.402 (difference -0.170, -0.317 to -0.023). Given the small sample sizes, multiple comparisons and mixed directions, these results do not establish reliable transfer to new drugs or targets.

### Retrospective temporal evaluation and robustness

To assess later-period performance, we evaluated a reduced pipeline—omitting Protein-HINT and the tabular protocol block, with tabular and integration weights refitted on TOP development data—on 322 phase records from 295 trials starting in 2021–2025, labelled via a separate two-tier procedure (Methods). In phase III (171 records, 95 labelled successes), Murshid804 reached an AUROC of 0.772 (95% CI 0.694–0.835), ahead of both the adapted language model alone (0.721, 0.639–0.790) and the tabular ensemble (0.702, 0.620–0.774; difference between Murshid804 and tabular ensemble 0.070, 0.004–0.136; Fig. 7a). In phase II (119 records, 32 successes), Murshid804 and the tabular ensemble performed similarly (0.649 and 0.646) while the standalone language model discriminated poorly (0.524). Phase I was uninformative: across 32 records (8 successes), AUROC was 0.422 (0.200–0.681), and four disputed success labels alone shifted AUROC from 0.314 to 0.564 across their 16 possible assignments. Calibration was substantially weaker than on TOP, with Brier scores of 0.344, 0.252 and 0.226 and expected calibration errors of 0.391, 0.269 and 0.160 across phases I–III. Because differences from TOP conflate changes in implementation, prevalence and automated outcome ascertainment, the phase III result reflects ranking agreement against automated labels under this reduced pipeline rather than full-system prospective accuracy.

The registry entries can change over a trial’s lifecycle and contain explicit identifiers, we quantified sensitivity to protocol fields and trial IDs across both tabular and full-system models. In an exploratory tabular ablation, retaining 13 of 20 structured protocol fields still improved AUROC over omitting the protocol block by 0.067, 0.036 and 0.019 across phases I–III (Fig. 7b and Supplementary Table 9). Across five full-system configurations (Table 3), removing the dedicated trial identifier from inference dossiers alone (C versus A) shifted AUROC by 0.001, −0.010 and −0.007, while restricting protocol features (B) lowered AUROC by 0.007, 0.012 and 0.013. Combining both restrictions (D) preserved AUROCs of 0.673, 0.725 and 0.805, and removing the entire added registry protocol block alongside the identifier (B0) yielded 0.630, 0.673 and 0.775. Because remaining inputs still included eligibility text, diseases and drug names, these ablations bound sensitivity to specific fields without ruling out trial recognition from other cues or reconstructing exact pre-start knowledge.

To inspect field-level revision patterns directly, we conducted a post hoc audit comparing historical and current registry versions for 36 test trials (18 completed and 18 terminated, withdrawn or suspended; 9 had their earliest recorded version after the assigned start date; Fig. 7c). Core design fields—randomisation, masking and primary purpose—never changed, whereas operational fields changed frequently and asymmetrically between completed and stopped trials: site counts changed in 25 of 36 trials (15 of 18 completed and 10 of 18 stopped), and the multicentre indicator switched in 7 completed versus 2 stopped trials. This pattern persisted among the 27 trials with a version dated on or before the start date, where site counts changed in 19. Across the full test split, a registry version posted publicly on or before the recorded start date existed for only 384–456 of 627, 1,032–1,194 of 1,654 and 767–878 of 1,146 records, depending on date precision (Supplementary Fig. 10).

## Discussion

Our decomposition of Murshid804 shows that the strongest predictors of clinical trial outcomes shift markedly across development phases. Along the sequential model-building path, registry protocol features delivered the largest discrimination gains in phases I and II, whereas integrating the domain-adapted language model drove the largest gain in phase III. Equally important, the practical value of integration depended on which tail of the ranking a reviewer inspected: in phase III, stacking added 35 labelled failures to the lowest-ranked quarter of trials while adding only eight labelled successes to the highest-ranked quarter.

Both benchmark structure and translational filtering help explain this phase dependence. Early-phase trials stop before completion far more often, and TOP assigns some failure labels from stop reasons such as poor accrual; protocol features therefore capture operational feasibility alongside biological promise. At the same time, clinical development acts as a sequential filter: early-phase studies still confront dosing, target-engagement and operational barriers (with target biology showing its clearest signal in phase II proof-of-concept trials), whereas interventions reaching phase III have largely cleared initial biological screening, shifting risk towards patient-population, endpoint and clinical-context synthesis that a language model reading the full trial dossier is better suited to capture. Discrimination persisted within completed trials, particularly in phase III, although conditioning on completion alters the evaluated cohort, and ordered model comparisons reflect the sequence in which components were added rather than independent shares of variance.

The modest incremental value of tabular target biology should be interpreted at the trial level rather than the programme level. Although human genetic support robustly predicts approval across drug programmes ^11–13^, a trial-level predictor already conditions on chemical structure, indication and eligibility criteria, which encode overlapping biological signal. Within those strata, static target annotations face two further constraints: roughly half of test trials lacked mapped human protein targets, and several of the largest gains occurred when the exact drug set had already appeared in development data—a pattern consistent with recognising prior drug experience rather than establishing broad biological transfer. The negative point estimate in phase III oncology reinforces that caution. Even so, individual phases were underpowered for small increments, and the pooled estimate remains compatible with a modest average gain. Structured biology may also contribute indirectly as context inside Protein-HINT and the language-model dossier, a pathway our ablations did not isolate; meanwhile, the unsupervised scale scores had limited alignment with recorded stop reasons (Supplementary Fig. 3) and should be viewed as pointers for manual review rather than validated failure mechanisms. To test whether the biology null result reflected mean-pooling dilution rather than a genuine signal ceiling, we replaced Scale 2 mean-pooling with learned per-target attention across mapped protein targets; phase-specific AUROC was unchanged (Δ =-0.0003 to-0.0017, all DeLong *p >* 0.24), and the biology delta in phase III oncology did not improve, confirming an annotation signal ceiling at the individual-trial level once molecule, disease, and eligibility are conditioned on. Eligibility criteria are designed partly to select patients for whom the biological mechanism is active; conditioning on eligibility text may therefore partially block the causal path from target biology to outcome, and the direct effect of biology under fixed protocol design remains an open question.

In phase II, the Stage 3A hybrid assigned weight 1.00 to the tabular branch, so the subsequent 0.039 AUROC gain under the unexposed validation fit reflects pure integration of tabular predictions with Clinical-Kev outputs. Yet the mechanism behind the language-model lift is harder to pin down than its size. Stacking the unadapted base model failed to improve the hybrid, whereas the adapted configuration helped substantially in phases II and III; however, those configurations differed in both model weights and dossier context, and public trial records may have appeared in the base model’s pretraining corpus ^31^. Moreover, since the calibrated scalar probability and the six language-model rubric scores entered the stacker together, isolating the contribution of the decomposed rubrics would require an ablation holding the scalar probability fixed.

Pairwise and capacity-based evaluations underscored why global AUROC alone gives an incomplete guide to deployment. Even where net AUROC barely moved in phase I, stacking re-ordered roughly one in five pairs—correcting about one in ten while reversing almost as many. In phase III, failure enrichment in the bottom tail dropped sharply when review capacity doubled from 25% to 50%, and even the lowest-ranked quarter still contained 116 labelled successes among 287 trials. Any automated stopping rule triggered by a low score would therefore risk discarding viable therapies ^25,32,33^.

Probability calibration proved similarly context-dependent. Against the automated 2021–2025 labels, the reduced pipeline incurred substantially larger calibration errors than on TOP, reflecting concurrent shifts in case mix, outcome prevalence, pipeline scope and label ascertainment that cannot be disentangled retrospectively; absolute risk estimates would require local validation and recalibration prior to operational use^29^. Direct comparisons with other recent trial-prediction models are likewise constrained by differing cohorts, temporal splits and outcome definitions^21,23,24,26,27^. While HINT offers a rigorous matched-record reference, superiority over newer multimodal systems remains untested.

Several methodological limitations bound interpretation. Excluding the 106 cross-phase-exposed validation records shifted test AUROC by less than 0.009 in every phase, but upstream model selection was held fixed and only 75 clean phase I validation records remained to fit eight stack parameters; additionally, most validation responses were recovered by trial identifier and mode without exact hash verification of the original dossier, and although matching full-input test scores from a separate run support consistency, they cannot verify every recovered validation state. Furthermore, contemporary ClinicalTrials.gov records and biological knowledge bases inevitably incorporate information accumulated after trial initiation^34^, and ablating selected fields cannot reconstruct true pre-start snapshots. Finally, the 2021–2025 cohort depended on retrieval and labelling filters, relied on a related language model for Tier 2 adjudication and contained four phase I labels inconsistent with the current rule, leaving it vulnerable to selection and correlated-error bias.

Taken together, these findings establish how distinct biological, protocol and textual representations improve retrospective within-phase ranking and failure prioritisation on benchmark outcomes, while clarifying where static biological annotations plateau. Translating such frameworks into real-world protocol review will require strictly time-stamped pre-start inputs, independent clinical adjudication separating efficacy, safety and operational failure, and prospective evaluation of how model-guided triage affects portfolio decisions and trial participants.

## Methods

### Study design and reporting

This retrospective development and evaluation study of trial outcome prediction models was informed by applicable trial-level items of TRIPOD+AI^35^; given the inclusion of a fine-tuned language model, we also consulted TRIPOD-LLM ^36^ and MI-CLAIM-GEN^37^. The unit of analysis is a trial record within a phase-specific split, and wherever trials span multiple phases we specify whether counts refer to records or unique trials. All analyses relied solely on public trial-level benchmark records, registry entries, published abstracts and biological annotations; no human participants were recruited and no individual participant data were analysed.

### Analysis hierarchy

The phase-specific TOP test splits remained fixed throughout. We initially compared archived models on identical test records across a pre-defined family of 36 paired contrasts; after identifying cross-phase validation exposure, we designated the refitted integration layer as the primary specification for this report while retaining the unfiltered fit for the original 36 contrasts.

Evaluations of the refit, input restrictions, registry status, therapeutic areas, novelty, calibration, fixed-capacity selection, cluster resampling, pooling and later-period label sensitivity represent additional analyses. No test labels were used to fit prediction weights, although development of the later-period labelling rules used the phase I TOP test split.

### Trial cohorts, splits and outcome

We used the TOP benchmark ^20^ exactly as distributed. Each record provides the NCT identifier, development phase, indications with ICD-10 codes, drugs with SMILES strings, eligibility criteria, registry status and stop reason as of 20 February 2021, and a binary outcome *y_i_* (1, success; 0, failure). Per the benchmark’s construction code, labels came from a commercial trial-outcome source, with otherwise unlabelled trials assigned as failures when stop reasons cited lack of efficacy, efficacy concerns or poor accrual. Development trials completed before 2014—shuffled within phase by the benchmark code before assigning approximately 10% to validation—whereas test trials started in 2014 or later, yielding 8,143 training, 907 validation and 3,427 test records across phases (Table 1). Explicit registry status and stop reason were excluded from all predictors since both informed outcome ascertainment; sample sizes were fixed by the distributed phase files and the later cohort.

### Notation and overview

For trial record *i* in a given phase, let *D_i_* denote its drug set, *T_i_* its mapped human protein targets and *C_i_* its ICD-10 codes. Unless stated otherwise, all models were trained and evaluated separately within each phase. The framework (Fig. 1c) yields four probabilities: *p*_PH_*_,i_* from Protein-HINT v2, *p*_tab_*_,i_* from the tabular ensemble, their Stage 3A hybrid blend *p*_A_*_,i_* and the Clinical-Kev probability *p*_K_*_,i_*, recalibrated to *p̃*_K_*_,i_*. Clinical-Kev additionally returns an overall feasibility score *F_i_* and five scale scores *s_i_*_1_ *,…,s_i_*_5_, and the final probability *p̂_i_* is a logistic function of **z***_i_*, the standardised vector of *p*_A_*_,i_*, *p̃*_K_*_,i_*, *F_i_* and *s_i_*_1_*,…,s_i_*_5_. Representation and base-model parameters were fitted on the training split, whereas blending weights, temperature scaling, Platt calibration and the stacker were fitted on validation data. Excluding exposed validation records applied specifically to refitting the downstream integration layer, while retaining the original hybrid weights, temperatures and upstream model selection.

### Multiscale representation

The five biological scales capture complementary aspects of the therapy and its clinical context. Across drugs or targets within a trial, features were averaged to summarise typical properties, while extreme values were retained to preserve any individual target’s safety liability or genetic support. *Empirical-Bayes priors.* Historical success rates for targets, ICD-10 categories and sponsors were shrunk towards the training prevalence *π*_0_. For a group *g* with *s_g_* successes across *c_g_* training trials,

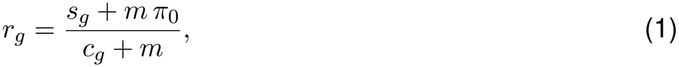

with *m* = 5 for targets, *m* = 10 for ICD-10 categories and *m* = 8 for sponsors, preventing sparse groups observed in only one or two trials from receiving extreme priors. For training records, *s_g_*, *c_g_* and *π*_0_ were computed leaving out the record’s own label.

#### Scale 1, molecule and ADMET

Tabular features comprised RDKit physicochemical descriptors (molecular weight, logP, topological polar surface area, quantitative estimate of drug-likeness, hydrogen-bond donors and acceptors, rotatable bonds, fraction of sp^3^ carbons, ring count, Lipinski violations and number of drugs) together with the mean 1,024-bit Morgan fingerprint ^38^, compressed via truncated singular value decomposition (SVD) fitted strictly on the training split. Within Protein-HINT v2, molecules were additionally encoded by HINT’s message-passing network with ADMET modules pretrained on auxiliary property data^20^.

#### Scale 2, target protein

Drugs were mapped to human protein targets via ChEMBL^39^, and target sequences were embedded with ESM-2 ^6^ (480 dimensions), averaged over *T_i_* and compressed with training-split SVD so that rarely observed or unseen targets could borrow signal from related proteins. Four target priors ***π****_i_* summarised historical evidence: an indicator of any mapped target, log(1 + |*T_i_*|)*/*log9, the centred target prior *r̄_i_* - *π*_0_ (where *r̄_i_* is the mean of *r_t_* over *T_i_*) and log(1 + *c̄_i_*)*/*log51, where *c̄_i_* is the mean target training count.

#### Scale 3, pathways and interactions

Mean pathway counts across mapped targets were extracted from Reactome^7^, paired with STRING ^8^ interaction degree and mean combined score as proxies for target centrality and pleiotropy.

#### Scale 4, safety and constraint

For each trial, the tabular model retained the maximum count of curated target safety liabilities in Open Targets ^9,40^. Gene-level constraint was defined as one minus the smallest available target-gene loss-of-function observed/expected ratio in gnomAD ^10^, clipped to [0, 1]; this reflects population genetic constraint rather than a direct measure of pharmacological safety.

#### Scale 5, genetics and disease

Target-level annotations included the highest small-molecule and antibody tractability scores and the strongest target–disease match across mapped targets (substituting half the overall association score—which may include known-drug evidence—when direct genetic or somatic-mutation evidence was absent). The clinical block comprised the shrunken ICD-10 category prior, eligibility complexity and training-split SVD of PubMedBERT embeddings^41^, all of which were already included in the molecular-and-clinical comparator.

#### Protocol layer

Twenty structured features were extracted from ClinicalTrials.gov version 2 records retrieved in 2026, excluding status and results modules: randomisation, double or greater masking, parallel and single-group designs, control arm presence, log arm count, two sponsor indicators (industry and combined NIH, federal or other), data-monitoring committee presence, healthy-volunteer eligibility, indicators for reported minimum and maximum ages, treatment purpose, log counts of primary outcomes, secondary outcomes, sites and countries, multicentre status, and the shrunken sponsor success prior (relative to the training mean) and log sponsor trial count (Supplementary Table 7). The full tabular protocol block also appended training-split SVD of PubMedBERT embeddings of the registry summary, so the protocol increment reflects both structured and text fields. Missing feature blocks were zero-filled, and eligibility criteria remained part of the clinical comparator throughout.

### Protein-HINT v2

HINT represents each trial as a 13-node interaction graph whose input nodes embed drug molecules, diseases (via the ICD-10 hierarchy) and eligibility criteria, whose intermediate nodes represent pretrained ADMET properties and their interactions with disease risk, and whose final node outputs a trial logit *ℓ_i_*^H^ through attention-weighted graph convolution and highway layers ^20^. Protein-HINT v2 preserves this backbone—upgraded with PubMedBERT criteria embeddings— and adds a gated residual protein branch so that target information refines the backbone’s prediction wherever a target is mapped while leaving it unchanged at initialisation. Denoting by **u***_i_* the 32-dimensional SVD of the ESM-2 target embedding and by h*_i_^m^*, h*_i_^d^* and h*_i_^T^* the backbone’s molecule, disease and trial embeddings, the branch computes

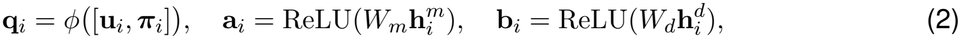

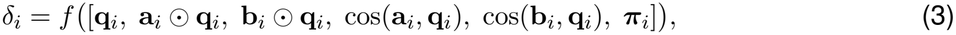

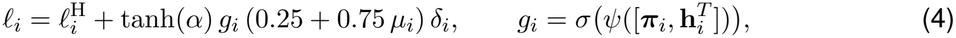

where *φ*, *f* and *ψ* are learned layers, *σ* is the logistic function and *µ_i_* indicates the presence of a target embedding or mapped target identifier. The products **a***_i_* ⊙ **q***_i_* and **b***_i_* ⊙ **q***_i_* capture learned compatibility features rather than measured binding affinities, and the gate *g_i_* receives h*_i_^T^* with its gradient detached so the residual cannot distort the backbone’s trial representation. Initialising *α* = 0 sets the starting logit equal to *ℓ_i_^H^*, while the factor 0.25 + 0.75 *µ_i_* attenuates the branch to a quarter when no target is mapped. Models were trained under binary cross-entropy, retaining the lowest validation-loss epoch; logits were temperature-scaled using *τ* chosen from 96 grid values in [0.25, 5] by validation negative log likelihood, and calibrated probabilities *σ*(*ℓ_i_/τ*) were averaged across five random seeds to yield *p*_PH_*_,i_*.

### Multiscale tabular ensemble and Stage 3A hybrid

Tree ensembles capture non-linear thresholds and feature interactions across heterogeneous scales, complemented by a regularised linear model. Our tabular ensemble combined a histogram gradient-boosting classifier (150 iterations, depth 4, learning rate 0.04, minimum 20 samples per leaf, L2 penalty 2), an extremely randomised trees classifier (300 trees, depth 8, minimum leaf size 8, square-root feature sampling) and an L2-regularised logistic regression on standardised features (*C* = 0.15), all fitted on the training split with all five biological scales and the protocol layer. Two sequential convex blends minimised validation Brier score,

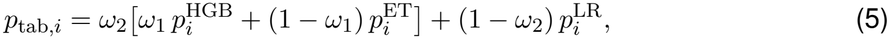

first combining the tree models and then blending them with logistic regression. The Stage 3A hybrid combined this tabular estimate with Protein-HINT v2,

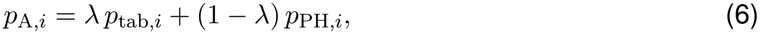

using validation-selected weights *λ* = 0.74, 1.00 and 0.54 in phases I, II and III. In the ablation series, protein, pathway and safety blocks were added sequentially, followed by remaining target annotations and protocol enrichment, with every configuration fitted identically.

### Trial dossiers and the domain-adapted language model

We used Kev-4B (Jared Palmer, https://github.com/jaredpalmer/kev), a structured decision model built on Qwen3.5-4B, to evaluate structured trial dossiers. Each dossier included the NCT identifier, phase, diseases and ICD-10 codes, drug names, up to six mapped targets with mechanism annotations, up to 2,400 characters of eligibility criteria, a scale 3–5 biology summary and a protocol summary of up to 900 characters (title, design including site count, planned primary endpoint and brief summary). In the hybrid configuration used for stacking, inference dossiers additionally included *p*_A_*_,i_* and signal summaries when available, allowing the model to weigh the structured estimate alongside trial text; supervised adaptation dossiers and standalone evaluations omitted all Stage 3A signals.

The model was adapted using LoRA^30^—replacing each adapted weight matrix *W*_0_ with *W*_0_ + *BA* while keeping *W*_0_ frozen—for two epochs (learning rate 2 × 10^-5^, effective batch size 8, bfloat16, maximum state length 768 tokens) on dossiers pooled across all 8,143 TOP training records. TOP outcome labels supervised both the binary success question and the PASS/FAIL decision, with no reference scale scores or failure mechanisms supplied during training. At inference, the model returned a success probability *p*_K_*_,i_*, a go/no-go decision, a primary risk category and six five-level rubric scores mapped to [0, 1]: overall feasibility *F_i_* and support for success at each biological scale (*s_i_*_1_ *,…,s_i_*_5_), with missing scores set to 0.5. Having never been supervised directly, these rubric scores represent model outputs rather than empirically measured trial properties.

### Integration and calibration

Raw probabilities from the adapted language model were poorly calibrated (Supplementary Fig. 5) and were therefore recalibrated via Platt scaling^42^, *p̃*_K_*_,i_* = *σ*(*a* + *bp*_K_*_,i_*), fitted on validation data with L2 penalty (*C* = 0.5). The final probability came from a stacked logistic regression^43^,

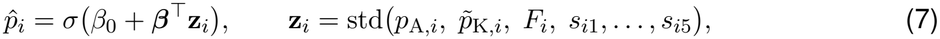

using L2 regularisation (*C* = 0.1) over eight inputs standardised by validation mean and standard deviation, with the same transformation applied at test time. Only these eight quantities enter the stacker; Protein-HINT v2, the tabular ensemble and all upstream representations reach it through *p*_A_*_,i_* and the trial dossier. A scalar fusion, *p*_F_*_,i_* = *w p*_A_*_,i_* + (1 - *w*) *p̃*_K_*_,i_* (with *w* selected over a 101-point grid by validation Brier score), served as a two-probability comparator omitting the rubric scores. For the primary analysis, we excluded validation records whose identifiers appeared in any phase’s adaptation training set before fitting Platt scaling, scalar fusion, standardisation and the stacker, retaining 75/117, 395/446 and 331/344 validation records (795 unique trials) and yielding scalar-fusion weights of 1.00, 1.00 and 0.85. No test or later-period identifier appeared in any training or validation split.

Prior to excluding overlapping trials, we recovered all 907 validation responses: 186 matched exact trial identifier, mode and input-state hash, whereas 721 matched by identifier and hybrid mode alone (Supplementary Note 4), preventing exact verification of the cached dossiers against reconstructed inputs. As a consistency check, we compared primary test scores against the separately archived full-input configuration A of the protocol sensitivity analysis; all 3,427 predictions matched to six decimal places, although both pipelines could reuse cached responses.

### Later-period cohort

We retrieved interventional drug trials starting in 2021–2025 with overall status of completed, terminated, withdrawn or suspended from the ClinicalTrials.gov version 2 API (up to 1,500 per phase), excluding studies without a resolvable chemical structure. Tier 1 rules assigned failures from stop reasons citing lack of efficacy, safety concerns or poor recruitment, or from a posted primary-endpoint *p* ≥ 0.05, and assigned successes from a posted primary-endpoint *p <* 0.05 or later-phase registration of the same intervention; administrative and ambiguous stops were censored. Tier 2 applied the base Kev-4B model to adjudicate remaining trials from registry fields and linked PubMed abstracts. Evaluated on the phase I TOP test split, this pipeline labelled 182 of 627 trials with 95.6% agreement against TOP labels (Cohen’s *κ* = 0.848); since rules were refined on this split, this reflects development agreement rather than independent validation (Supplementary Fig. 2 and Supplementary Table 8). For the later cohort, we refitted the tabular ensemble without protocol features on TOP development data and fitted Platt scaling and the stacker separately on TOP validation data. Available records indicate no additional training of the adapted language model, although exact served weights at inference were not fingerprinted. In phase I, four success labels arose from a *p*-value rule excluded by the current implementation for known phase I trials, so we recomputed AUROC across all 16 possible assignments of those four labels while holding scores and remaining labels fixed.

### Registry version audit and time-sensitivity analysis

Using contemporary registry records for all 11,601 distinct TOP identifiers, we audited historical versions for 36 test trials. With a fixed random seed, we sampled six trials per phase from both completed and stopped status groups among records first submitted in quality-controlled form no later than 31 days after the recorded start date, comparing the latest version dated on or before start against the contemporary record (retaining nine trials whose earliest available version post-dated start as explicitly flagged fallbacks). Public availability was assessed separately from first public posting dates, accounting for the full date interval when start dates had monthly resolution (Supplementary Fig. 10). Extracted version-history fields were cross-checked against contemporary API records for seven trials, noting that an early version date need not coincide with its public posting date. We tallied field-level revisions across arm and outcome counts, locations, countries, committee status and sponsor, and computed the share of success–failure pairs within and across completed, stopped and other status groups (scored 1, 0 and 0.5, respectively, for the ordinal diagnostic).

In a separate exploratory tabular implementation, we compared all 20 structured protocol fields against omitting the protocol block or retaining 13 design fields after removing both outcome counts, site and country counts, multicentre status and both sponsor-history variables (Supplementary Table 9).

The full-system sensitivity analysis evaluated five configurations: configuration A used the full protocol block and trial identifier; configuration B zeroed six tabular variables (arm count, data-monitoring committee status, secondary outcome count, site count, multicentre status and country count), dropped cached protocol embeddings and omitted arm counts, site counts and the brief summary from the dossier (retaining primary outcome count and sponsor history in the tabular model); configuration C removed only the dedicated NCT identifier field from inference dossiers; configuration D combined B and C; and configuration B0 removed the entire added registry protocol block, dossier summary and dedicated identifier. These input restrictions applied at inference and did not remove identifiers from the original adaptation corpus. For configurations B, D and B0, the tabular ensemble and its hybrid blend were refitted on the restricted inputs using existing Protein-HINT signals, Clinical-Kev was re-evaluated on the matching dossiers, and Platt scaling and stacking were refitted on the filtered validation split (noting that the 13-field tabular ablation and configuration B removed distinct feature subsets).

## Statistical analysis

AUROC confidence intervals and paired contrasts used the DeLong method ^44^ with half credit for ties, implemented via pairwise comparisons or the equivalent fast midrank algorithm ^45^. Holm’s procedure ^46^ adjusted the original family of 36 paired TOP contrasts, whereas additional analyses report two-sided unadjusted 95% intervals conditional on the fitted models; single-model intervals use logit-transformed DeLong estimates and paired differences use normal intervals on the difference scale.

Average precision was computed as precision weighted by successive recall increments. Calibration was evaluated via Brier score, ten-bin equal-width expected calibration error, a calibration-in-the-large intercept (fitted with predicted log odds as an offset) and a joint calibration slope, with Wilson intervals on reliability diagrams^29^. Binary threshold metrics used a 0.5 cutoff. For confidence-threshold analyses, we retained high-confidence records with |2*p̂* - 1| ≥ 0.8 and defined the borderline band as |2*p̂* - 1| *<* 0.3; selective prediction ranked trials by |*p̂* - 0.5| and reported accuracy alongside the retained subset’s majority-class rate. Matched-coverage comparisons retained the 289 highest- or lowest-scored phase III records per model, using 2,000 paired bootstrap resamples of phase III trial IDs (repeating fixed-capacity ranking in each resample) for the success-yield contrast. Net benefit for advancing a trial was defined as TP*/n* - (FP*/n*)*p_t_/*(1-*p_t_*)^33^.

For biological features, the minimal detectable difference at 80% power (two-sided *α* = 0.05) was calculated as 2.80 times the standard error of the paired difference; pooled increments used inverse-variance weights with Cochran’s *Q*, and subgroup interactions were estimated as differences in increments with 2,000 within-stratum bootstrap replicates. Therapeutic areas were defined by any ICD-10 code in C00–D49 for oncology and by the first-listed diagnostic chapter for chapters with at least 100 test records in a phase. Cluster bootstraps (2,000 replicates) resampled drug sets, lead sponsors, three-character ICD-10 codes or connected components linked by shared drug sets or sponsors.

Drug-set overlap in Table 1 was measured across development phases, whereas the Fig. 3c subgroup contrast used exact drug-name sets within phase. The novelty analysis classified a test record as unseen when none of its SMILES strings (or none of its mapped UniProt identifiers for target novelty, excluding unmapped records) appeared in training or validation across phases. Stopped trials comprised terminated, withdrawn and suspended records. For exploratory risk attribution, stop reasons were grouped by keyword into safety, accrual, efficacy, business and other categories; labeller agreement was quantified using Wilson intervals and Cohen’s *κ*^47^.

### Pairwise ranking decomposition and fixed-capacity enrichment

Within each phase, we aligned final-stack and Stage 3A predictions by NCT identifier, verified identical labels against the hybrid signal file and retained all test records. For each pair (*i, j*) with *y_i_* = 1 and *y_j_* = 0, let *r_ij_* (*p*) = sign(*p_i_* - *p_j_*); a correction transitions from *r_ij_*(*p*_A_) =-1 to *r_ij_* (*p*^) = 1, and a reversal is the opposite. With *n*_+_ successes and *n*_−_ failures, the net concordance change including half credit for ties is

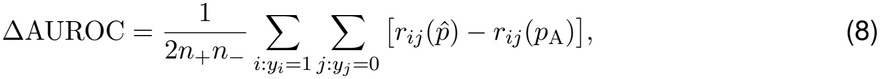

so every correction adds 1*/*(*n*_+_*n*_−_) and every reversal subtracts the same amount; as each trial enters multiple pairs, these counts are descriptive.

For fixed-capacity selection, *k* was set to the nearest integer to 0.25*n* or 0.50*n* (rounding half upward) among *n* phase records. Letting T*_k_*(*p*) and B*_k_*(*p*) denote the *k* highest- and lowest-scored records under score *p*, success and failure enrichment were defined as

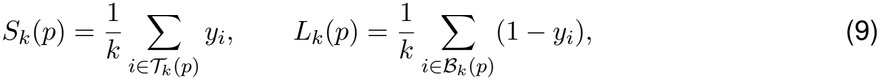

reporting *S_k_*(*p*^)-*S_k_*(*p*_A_) and *L_k_*(*p*^)-*L_k_*(*p*_A_). Both tails were selected independently using ascending NCT identifier as a deterministic tie-breaker; at 50% capacity the tails partition phases II and III (making both differences identical by construction) while sharing one record in odd-sized phase I. Unadjusted 95% percentile intervals came from 2,000 paired within-phase bootstrap resamples (NumPy default generator, seed 20261222), repeating fixed-capacity ranking in every resample with no threshold optimisation or record exclusion. This 25%/50% analysis (287 phase III records at 25%) is separate from the matched-coverage comparison of 289 phase III records above, and neither was prespecified during initial model development.

### Recomputation of test metrics

Within each phase, archived predictions saved to six decimal places were matched to TOP labels by trial identifier to independently recompute AUROC, average precision, Brier score and ten-bin expected calibration error for the primary and unfiltered stacks, all five protocol-sensitivity configurations and the reduced later-cohort model, along with ranking, fixed-capacity and calibration metrics for the primary stack. For consistency across tables, main AUROC tables report logit-transformed DeLong intervals throughout, including where repository scripts report bootstrap intervals. These checks verify evaluation of saved predictions without reproducing training or independently adjudicating outcomes.

### Use of large language models

Generative AI was used to improve manuscript clarity, coherence, and flow after the authors independently developed, discussed, and drafted the scientific content.

## Data availability

The Trial Outcome Prediction benchmark is available at https://github.com/futianfan/clinical-trial-outcome-prediction under the providers’ non-commercial terms. It incorporates commercial outcome information. We do not redistribute the original commercial records. Current and historical trial records are available from ClinicalTrials.gov. The biological resources are listed in Methods and Supplementary Table 7. The repository cited below contains the TOP refit and protocol sensitivity scores (Experiments 1 and 2) and the later-cohort scores and automated labels.

## Code availability

The model implementation and analysis scripts are available at https://github.com/rizwanqureshi123/Murshid804/tree/122c5ba. The scripts cover refitting the integration layer, testing sensitivity to protocol inputs, preparing materials for blinded adjudication and analysing biological subgroups. We report no human adjudication results. The archived predictions allow evaluation without retraining. Reproducing the full training and inference workflow also requires the original inputs, model weights and cached responses.

## Data Availability

The publicly available clinical trial benchmark data used in this study are available at https://github.com/futianfan/clinical-trial-outcome-prediction. The Murshid804 implementation and associated research materials are available at https://github.com/rizwanqureshi123/Murshid804.

https://github.com/futianfan/clinical-trial-outcome-prediction

## Acknowledgements

The Cancer Prevention and Research Institute of Texas partially supported this work (RP240117). The funder had no role in study design, data collection, analysis, interpretation or manuscript preparation.

## Author contributions

R.Q., A.M. and J.W. conceived the study. R.Q. and A.M. contributed equally to data acquisition and processing, model development and implementation, experimental design, statistical analysis, validation, visualisation and drafting the manuscript. A.Z. contributed to the investigation and data analysis. J.W. critically reviewed and edited the manuscript. All authors reviewed and approved the final manuscript.

