## Supplementary Information for "Predicting clinical trial outcomes by integrating multiscale biology and protocols with an adapted language model"


### Contents

Supplementary Notes 1–5; Supplementary Tables 1–14; Supplementary Figures 1–11.



| Item | Content |
| --- | --- |
| Note 1 | Analysis populations and model versions |
| Note 2 | Registry version audit: procedure, sample and limitations |
| Note 3 | Analyses added after the primary results (post hoc) |
| Note 4 | Validation-split exposure and the integration layer |
| Note 5 | Later-period cohort: labels, reduced stack and label sensitivity |
| Tables 1–5, 8 | All TOP metrics; 36 paired comparisons; drug-set cluster bootstrap; status-stratified discrimination; later-period cohort; labeller agreement |
| Tables 6–7 | Validation response recovery and paired changes after refitting, feature sources and timing |
| Tables 9–12 | Time-sensitivity re-implementation; biology reassessment; label diagnostics; dependence among records |
| Tables 13–14 | Discrimination by therapeutic area; fixed-capacity ranking and enrichment |
| Figures 1–5 | Scale ablation; labeller audit; risk attribution versus stop reason; mapped versus unmapped targets; comparator calibration |
| Figures 6–8 | Multi-way cluster bootstrap; biology increment in all pre-declared strata; later-period cohort detail |
| Figures 9–11 | What the TOP label measures; registry audit detail; decision curves |



### Supplementary Note 1. Analysis populations and model versions

The primary TOP stack was fitted on validation records whose identifiers did not occur in pooled language-model training. In main Figs. 2–6, the adapted stack is this refit. Supplementary Tables 1, 4, 6, 13 and 14 identify the primary estimates. Supplementary Tables 2, 3, 11 and 12 and Supplementary Figs. 4–6, 9 and 11 retain results for the original, unfiltered stack. The two fits share the same held-out trials. The later cohort uses a separate reduced system.

### Supplementary Note 2. Registry version audit

*Purpose.* Protocol features and the language-model protocol summary were derived from the current ClinicalTrials.gov record of each trial. The audit asked which fields differed between early and contemporary records and whether differences depend on the trial's outcome.

*Records.* Current ClinicalTrials.gov records were available for all 11,601 distinct TOP identifiers. The registry's public version-history display supplied the earlier records for the 36-case comparison.

*Public availability.* The earliest submitted version meeting quality control and the first publicly posted version have different dates. We used first public posting to assess availability. For month-only start dates, the endpoints of the interval are counts posted by the first and last possible days of that month. The resulting ranges are 384–456, 1,032–1,194 and 767–878 test records in phases I–III. Counts strictly earlier than the earliest possible start are 379, 1,017 and 743. These comparisons establish first posting only. The public availability of each subsequent revision must be checked separately.

*Sample.* Thirty-six test trials were drawn with a fixed random seed: six per phase within each registry status group (registered as completed; terminated, withdrawn or suspended), among trials whose first submission meeting quality control was no later than 31 days after the recorded start. For nine trials no version was dated on or before the start date, and the first version (dated after the recorded start) was used. The sample is designed to detect whether change occurs and whether it differs by registry status, not to estimate its prevalence in the test set.

*Extraction.* The registry history audit compared arm, outcome, site and country counts, design fields, committee status and sponsor information. After correcting the handling of site status and postal codes, all 36 records were re-extracted. Checks against the current API agreed on seven fields for seven trials.

*Limitations.* Thirty-six trials give imprecise estimates of the frequency of change. Start dates themselves were revised in some records, so “start-date version” refers to the recorded start date at retrieval. The CPU sensitivity analysis removed selected fields from contemporary records; it does not establish historical performance of the language model or the full stack.

### Supplementary Note 3. Analyses added after the primary results

Post hoc analyses included the registry audit and tabular sensitivity study (Supplementary Table 9), power and subgroup calculations (Supplementary Table 10 and Supplementary Fig. 7), status diagnostics (Supplementary Table 11), clustering (Supplementary Table 12), therapeutic areas (Supplementary Table 13), pairwise ranking and capacity (Supplementary Table 14), matched selection (main Fig. 5), and later-period label sensitivity (Note 5). The full-system input restrictions in main Table 3 differ from the 13-field tabular study. The TOP phase I test set informed the later labelling rules and cannot independently validate them.

### Supplementary Note 4. Validation-split exposure and the integration layer

The language model was adapted on dossiers of all TOP training records pooled across phases. Trials registered as combined phases appear in more than one phase file, so a trial can belong to the validation split of one phase and the training split of another. An independent check of trial identifiers found 106 such validation trials, all with identical labels in both files: 42 of 117 in phase I (all from the phase II training split), 51 of 446 in phase II (32 from phase I and 19 from phase III training) and 13 of 344 in phase III. The remaining 801 validation records (75, 395 and 331) correspond to 795 unique trials. No TOP test or later-period trial identifier appeared in any supervised training or validation data.

The primary refit used recovered responses. Of 907 records before exclusion, 186 matched by trial identifier, hybrid mode and input-state hash, and 721 matched by identifier and mode alone. No response was missing, but the second route does not verify exact dossier identity. The original and refitted models used identical test records. The primary test scores agreed with configuration A of the protocol analysis at six-decimal precision. This comparison does not independently validate the recovered inputs or the served model weights. Supplementary Table 6 reports the recovery counts and paired changes.

### Supplementary Note 5. Later-period cohort: labels, reduced stack and label sensitivity

The later-period cohort differs from the TOP evaluation in three respects. First, its outcome labels were assigned by a two-tier automated procedure (Methods) rather than by the TOP construction, and the rules were refined while inspecting phase I TOP test trials. Second, the later tabular evaluation omitted the protocol block and Protein-HINT v2, so the hybrid input to the stack was the biology-only tabular ensemble, refitted on TOP training data, and the Platt scaling and stacker were refitted on the TOP validation split. Third, the cohort is small: 32, 119 and 171 records in phases I–III with 8, 32 and 95 labelled successes. Restricting to rule-labelled trials gave stack AUROC 0.382, 0.640 and 0.758, and restricting to trials registered as completed gave 0.582 in phase II and 0.782 in phase III (Supplementary Table 5 and Supplementary Fig. 8).

In phase I, four success labels (NCT05627518, NCT06192589, NCT05741710 and NCT06056570) arose from a rule based on a posted primary-endpoint $p < 0.05$, although the archived phase field parses as phase I and the current labelling code excludes that known phase from this route. Holding scores and all other labels fixed, AUROC across the 16 possible assignments of these four labels ranged from 0.314 to 0.564, average precision from 0.179 to 0.262 and the Brier score from 0.328 to 0.371. These 32 records do not provide a precise estimate of discrimination.

**Supplementary Table 1. TOP test metrics by model and fit.** AUROC with DeLong 95% CI; AP, average precision; ECE, expected calibration error (10 equal-width bins); threshold metrics at 0.5. Recomputed from archived per-trial predictions.

| Phase | Model | $n$ | Events | AUROC (95% CI) | AP | Brier | ECE | Cal. slope | Offset int. | Sens. | Spec. |
|---|---|---|---|---|---|---|---|---|---|---|---|
| I | Tabular: molecular + clinical | 627 | 347 | 0.597 (0.552–0.641) | 0.649 | 0.243 | 0.049 | 0.70 | -0.20 | 0.84 | 0.26 |
| I | Tabular: + pathway/PPI | 627 | 347 | 0.587 (0.542–0.631) | 0.643 | 0.245 | 0.055 | 0.59 | -0.15 | 0.81 | 0.32 |
| I | Fine-tuned LLM, hybrid prompt (raw) | 627 | 347 | 0.662 (0.618–0.703) | 0.675 | 0.239 | 0.081 | 3.76 | -0.10 | 0.97 | 0.10 |
| I | Base LLM, standalone | 627 | 347 | 0.566 (0.520–0.610) | 0.600 | 0.272 | 0.160 | 0.40 | -0.71 | 0.97 | 0.07 |
| I | Tabular: + protein embedding | 627 | 347 | 0.576 (0.530–0.620) | 0.635 | 0.249 | 0.084 | 0.47 | -0.19 | 0.80 | 0.31 |
| I | Protein-HINT v2 | 627 | 347 | 0.592 (0.547–0.636) | 0.653 | 0.243 | 0.050 | 0.69 | -0.17 | 0.80 | 0.30 |
| I | Tabular: + safety/LoF | 627 | 347 | 0.587 (0.542–0.631) | 0.644 | 0.244 | 0.058 | 0.63 | -0.15 | 0.82 | 0.31 |
| I | Stack, base LLM | 627 | 347 | 0.650 (0.605–0.691) | 0.683 | 0.231 | 0.048 | 0.86 | -0.17 | 0.82 | 0.40 |
| I | Tabular hybrid | 627 | 347 | 0.681 (0.638–0.721) | 0.715 | 0.224 | 0.028 | 1.14 | -0.11 | 0.76 | 0.52 |
| I | Tabular: + registry protocol | 627 | 347 | 0.683 (0.640–0.723) | 0.718 | 0.223 | 0.026 | 0.96 | -0.09 | 0.71 | 0.55 |
| I | Adapted LLM, standalone | 627 | 347 | 0.656 (0.612–0.698) | 0.665 | 0.318 | 0.294 | 0.68 | -1.75 | 0.98 | 0.07 |
| I | HINT (released predictions) | 627 | 347 | 0.564 (0.519–0.608) | 0.635 | 0.247 | 0.059 | 0.53 | -0.14 | 0.79 | 0.27 |
| I | Stack, unfiltered | 627 | 347 | 0.694 (0.651–0.734) | 0.717 | 0.220 | 0.045 | 1.05 | -0.20 | 0.80 | 0.45 |
| I | Stack, primary | 627 | 347 | 0.685 (0.642–0.725) | 0.708 | 0.222 | 0.039 | 0.96 | -0.14 | 0.80 | 0.46 |
| I | Tabular: all five scales | 627 | 347 | 0.595 (0.550–0.638) | 0.652 | 0.242 | 0.045 | 0.71 | -0.16 | 0.82 | 0.30 |
| II | Tabular: molecular + clinical | 1654 | 918 | 0.640 (0.613–0.666) | 0.698 | 0.233 | 0.035 | 1.16 | 0.15 | 0.62 | 0.57 |
| II | Tabular: + pathway/PPI | 1654 | 918 | 0.642 (0.615–0.668) | 0.708 | 0.233 | 0.037 | 1.23 | 0.16 | 0.64 | 0.55 |
| II | Fine-tuned LLM, hybrid prompt (raw) | 1654 | 918 | 0.698 (0.672–0.722) | 0.734 | 0.229 | 0.077 | 1.74 | 0.15 | 0.84 | 0.41 |
| II | Base LLM, standalone | 1654 | 918 | 0.586 (0.558–0.613) | 0.620 | 0.271 | 0.172 | 0.66 | -0.80 | 0.98 | 0.07 |
| II | Tabular: + protein embedding | 1654 | 918 | 0.643 (0.616–0.668) | 0.706 | 0.233 | 0.037 | 1.22 | 0.15 | 0.63 | 0.57 |
| II | Protein-HINT v2 | 1654 | 918 | 0.650 (0.623–0.676) | 0.698 | 0.231 | 0.030 | 0.80 | 0.06 | 0.68 | 0.52 |
| II | Tabular: + safety/LoF | 1654 | 918 | 0.643 (0.616–0.669) | 0.708 | 0.233 | 0.037 | 1.23 | 0.15 | 0.63 | 0.56 |
| II | Stack, base LLM | 1654 | 918 | 0.685 (0.659–0.709) | 0.730 | 0.224 | 0.051 | 0.86 | 0.18 | 0.64 | 0.60 |
| II | Tabular hybrid | 1654 | 918 | 0.708 (0.683–0.732) | 0.761 | 0.216 | 0.033 | 1.13 | 0.11 | 0.70 | 0.58 |
| II | Tabular: + registry protocol | 1654 | 918 | 0.708 (0.683–0.732) | 0.761 | 0.216 | 0.033 | 1.13 | 0.11 | 0.70 | 0.58 |
| II | Adapted LLM, standalone | 1654 | 918 | 0.700 (0.675–0.725) | 0.743 | 0.311 | 0.288 | 0.80 | -1.74 | 0.98 | 0.07 |
| II | HINT (released predictions) | 1654 | 918 | 0.646 (0.619–0.672) | 0.691 | 0.233 | 0.045 | 0.92 | 0.20 | 0.57 | 0.67 |
| II | Stack, unfiltered | 1654 | 918 | 0.751 (0.727–0.774) | 0.793 | 0.201 | 0.016 | 0.99 | 0.01 | 0.73 | 0.63 |
| II | Stack, primary | 1654 | 918 | 0.748 (0.724–0.770) | 0.791 | 0.202 | 0.018 | 1.05 | 0.07 | 0.71 | 0.65 |
| II | Tabular: all five scales | 1654 | 918 | 0.651 (0.624–0.676) | 0.714 | 0.231 | 0.035 | 1.25 | 0.15 | 0.64 | 0.56 |
| III | Tabular: molecular + clinical | 1146 | 859 | 0.711 (0.676–0.744) | 0.871 | 0.176 | 0.088 | 1.13 | 0.47 | 0.88 | 0.32 |
| III | Tabular: + pathway/PPI | 1146 | 859 | 0.716 (0.682–0.748) | 0.877 | 0.175 | 0.085 | 1.15 | 0.45 | 0.89 | 0.32 |
| III | Fine-tuned LLM, hybrid prompt (raw) | 1146 | 859 | 0.788 (0.757–0.817) | 0.907 | 0.170 | 0.128 | 2.31 | 0.25 | 0.98 | 0.12 |
| III | Base LLM, standalone | 1146 | 859 | 0.613 (0.576–0.648) | 0.827 | 0.184 | 0.035 | 0.82 | -0.05 | 0.98 | 0.04 |
| III | Tabular: + protein embedding | 1146 | 859 | 0.718 (0.683–0.750) | 0.878 | 0.175 | 0.085 | 1.13 | 0.46 | 0.88 | 0.33 |
| III | Protein-HINT v2 | 1146 | 859 | 0.727 (0.693–0.759) | 0.882 | 0.173 | 0.074 | 0.92 | 0.43 | 0.86 | 0.39 |
| III | Tabular: + safety/LoF | 1146 | 859 | 0.718 (0.683–0.749) | 0.878 | 0.175 | 0.085 | 1.15 | 0.45 | 0.88 | 0.31 |
| III | Stack, base LLM | 1146 | 859 | 0.754 (0.721–0.784) | 0.892 | 0.163 | 0.060 | 1.00 | 0.29 | 0.89 | 0.34 |
| III | Tabular hybrid | 1146 | 859 | 0.755 (0.722–0.785) | 0.893 | 0.164 | 0.068 | 1.26 | 0.38 | 0.88 | 0.37 |
| III | Tabular: + registry protocol | 1146 | 859 | 0.747 (0.713–0.777) | 0.890 | 0.164 | 0.064 | 1.22 | 0.35 | 0.90 | 0.34 |
| III | Adapted LLM, standalone | 1146 | 859 | 0.789 (0.757–0.817) | 0.909 | 0.182 | 0.138 | 1.04 | -1.15 | 0.98 | 0.08 |
| III | HINT (released predictions) | 1146 | 859 | 0.721 (0.685–0.754) | 0.868 | 0.168 | 0.050 | 0.83 | 0.25 | 0.88 | 0.43 |
| III | Stack, unfiltered | 1146 | 859 | 0.824 (0.794–0.850) | 0.923 | 0.137 | 0.036 | 1.26 | 0.12 | 0.92 | 0.46 |
| III | Stack, primary | 1146 | 859 | 0.823 (0.794–0.850) | 0.923 | 0.138 | 0.035 | 1.28 | 0.08 | 0.93 | 0.43 |
| III | Tabular: all five scales | 1146 | 859 | 0.718 (0.684–0.750) | 0.878 | 0.175 | 0.084 | 1.14 | 0.45 | 0.88 | 0.32 |

**Supplementary Table 2. Original paired comparisons on the TOP test split.** LoRA stack denotes the unfiltered fit. Paired DeLong test; $p_{\mathrm{Holm}}$ adjusted over all 36 comparisons. $\Delta$AP and $\Delta$Brier are point differences (new minus reference).

| Phase | Comparison (new vs reference) | $\Delta$AUROC (95% CI) | $p$ | $p_{\mathrm{Holm}}$ | $\Delta$AP | $\Delta$Brier |
|---|---|---|---|---|---|---|
| I | Target-derived features added to Mol+Clinical | -0.002 (-0.030 to +0.026) | 0.88 | 1.00 | +0.003 | -0.001 |
| I | Protocol features added to all biology | +0.088 (+0.044 to +0.133) | $< 0.001$ | 0.002 | +0.066 | -0.019 |
| I | Protein-HINT v2 vs stock HINT | +0.028 (-0.001 to +0.056) | 0.056 | 0.67 | +0.018 | -0.004 |
| I | Hybrid vs Protein-HINT v2 | +0.089 (+0.053 to +0.125) | $1.3 \times 10^{-6}$ | $2.9 \times 10^{-5}$ | +0.062 | -0.018 |
| I | LoRA stack vs Hybrid (incremental LLM value) | +0.013 (-0.009 to +0.035) | 0.25 | 1.00 | +0.002 | -0.004 |
| I | Base-Kev stack vs Hybrid | -0.031 (-0.059 to -0.004) | 0.026 | 0.38 | -0.032 | +0.007 |
| I | LoRA stack vs Base-Kev stack | +0.044 (+0.013 to +0.076) | 0.006 | 0.099 | +0.034 | -0.011 |
| I | Adapted vs base standalone | +0.090 (+0.044 to +0.136) | $< 0.001$ | 0.002 | +0.065 | +0.046 |
| I | LoRA stack vs base standalone | +0.128 (+0.074 to +0.182) | $2.9 \times 10^{-6}$ | $6.5 \times 10^{-5}$ | +0.117 | -0.051 |
| I | Adapted standalone vs Hybrid | -0.025 (-0.070 to +0.021) | 0.29 | 1.00 | -0.050 | +0.094 |
| I | Mol+Clinical GBDT vs stock HINT | +0.033 (-0.015 to +0.081) | 0.18 | 1.00 | +0.014 | -0.004 |
| I | LoRA stack vs stock HINT | +0.130 (+0.081 to +0.179) | $2.2 \times 10^{-7}$ | $5.6 \times 10^{-6}$ | +0.081 | -0.027 |
| II | Target-derived features added to Mol+Clinical | +0.011 (+0.001 to +0.020) | 0.033 | 0.46 | +0.015 | -0.002 |
| II | Protocol features added to all biology | +0.058 (+0.038 to +0.078) | $1.9 \times 10^{-8}$ | $5.0 \times 10^{-7}$ | +0.047 | -0.015 |
| II | Protein-HINT v2 vs stock HINT | +0.004 (-0.011 to +0.019) | 0.57 | 1.00 | +0.007 | -0.002 |
| II | Hybrid vs Protein-HINT v2 | +0.058 (+0.035 to +0.081) | $7.2 \times 10^{-7}$ | $1.7 \times 10^{-5}$ | +0.063 | -0.015 |
| II | LoRA stack vs Hybrid (incremental LLM value) | +0.043 (+0.031 to +0.055) | $5.9 \times 10^{-13}$ | $1.7 \times 10^{-11}$ | +0.032 | -0.015 |
| II | Base-Kev stack vs Hybrid | -0.024 (-0.036 to -0.012) | $< 0.001$ | 0.002 | -0.031 | +0.008 |
| II | LoRA stack vs Base-Kev stack | +0.067 (+0.051 to +0.083) | $4.9 \times 10^{-17}$ | $1.6 \times 10^{-15}$ | +0.064 | -0.023 |
| II | Adapted vs base standalone | +0.114 (+0.087 to +0.141) | $1.6 \times 10^{-16}$ | $5.1 \times 10^{-15}$ | +0.123 | +0.041 |
| II | LoRA stack vs base standalone | +0.165 (+0.134 to +0.196) | $1.6 \times 10^{-25}$ | $5.8 \times 10^{-24}$ | +0.173 | -0.070 |
| II | Adapted standalone vs Hybrid | -0.008 (-0.035 to +0.019) | 0.57 | 1.00 | -0.018 | +0.095 |
| II | Mol+Clinical GBDT vs stock HINT | -0.006 (-0.023 to +0.012) | 0.51 | 1.00 | +0.008 | 0.000 |
| II | LoRA stack vs stock HINT | +0.106 (+0.081 to +0.130) | $2.0 \times 10^{-17}$ | $6.6 \times 10^{-16}$ | +0.103 | -0.032 |
| III | Target-derived features added to Mol+Clinical | +0.007 (-0.002 to +0.016) | 0.12 | 1.00 | +0.008 | -0.001 |
| III | Protocol features added to all biology | +0.028 (+0.006 to +0.050) | 0.012 | 0.19 | +0.011 | -0.011 |
| III | Protein-HINT v2 vs stock HINT | +0.006 (-0.013 to +0.026) | 0.54 | 1.00 | +0.014 | +0.005 |
| III | Hybrid vs Protein-HINT v2 | +0.028 (+0.014 to +0.042) | $< 0.001$ | 0.002 | +0.011 | -0.008 |
| III | LoRA stack vs Hybrid (incremental LLM value) | +0.069 (+0.049 to +0.090) | $4.6 \times 10^{-11}$ | $1.2 \times 10^{-9}$ | +0.030 | -0.027 |
| III | Base-Kev stack vs Hybrid | -0.001 (-0.014 to +0.012) | 0.87 | 1.00 | -0.001 | -0.002 |
| III | LoRA stack vs Base-Kev stack | +0.070 (+0.051 to +0.090) | $2.3 \times 10^{-12}$ | $6.6 \times 10^{-11}$ | +0.031 | -0.025 |
| III | Adapted vs base standalone | +0.176 (+0.140 to +0.211) | $8.5 \times 10^{-22}$ | $2.9 \times 10^{-20}$ | +0.082 | -0.002 |
| III | LoRA stack vs base standalone | +0.211 (+0.173 to +0.248) | $3.0 \times 10^{-28}$ | $1.1 \times 10^{-26}$ | +0.096 | -0.047 |
| III | Adapted standalone vs Hybrid | +0.034 (+0.002 to +0.066) | 0.037 | 0.48 | +0.016 | +0.017 |
| III | Mol+Clinical GBDT vs stock HINT | -0.010 (-0.033 to +0.014) | 0.43 | 1.00 | +0.003 | +0.008 |
| III | LoRA stack vs stock HINT | +0.103 (+0.075 to +0.131) | $4.4 \times 10^{-13}$ | $1.3 \times 10^{-11}$ | +0.055 | -0.031 |

**Supplementary Table 3. Drug-set cluster bootstrap.** Stack comparisons use the original unfiltered fit. 2,000 replicates resampling groups of test records with an identical drug set (seed 20261211). Proportion $\leq 0$: share of replicates in which the difference was not positive.

| Phase | Comparison | Clusters | $\Delta$AUROC 95% interval | Proportion $\leq 0$ |
|---|---|---|---|---|
| I | LoRA stack vs Hybrid | 596 | -0.0090 to +0.0356 | 0.114 |
| I | All biology vs Mol+Clinical | 596 | -0.0301 to +0.0248 | 0.557 |
| I | Protocol vs all biology | 596 | +0.0422 to +0.1337 | 0.000 |
| II | LoRA stack vs Hybrid | 1451 | +0.0309 to +0.0559 | 0.000 |
| II | All biology vs Mol+Clinical | 1451 | +0.0006 to +0.0205 | 0.019 |
| II | Protocol vs all biology | 1451 | +0.0374 to +0.0778 | 0.000 |
| III | LoRA stack vs Hybrid | 989 | +0.0481 to +0.0910 | 0.000 |
| III | All biology vs Mol+Clinical | 989 | -0.0030 to +0.0178 | 0.077 |
| III | Protocol vs all biology | 989 | +0.0055 to +0.0514 | 0.007 |

**Supplementary Table 4. Registry status and status-stratified discrimination (TOP test).** Registry status is not a model input. Status-only references: completed indicator and ordinal score (stopped 0, ongoing/unknown 0.5, completed 1). Model AUROCs (95% CI) on all records, completed records only, records not stopped, and for predicting completed status.

| Phase | Score | All records | Completed only | Not stopped | Predicting completion |
| --- | --- | --- | --- | --- | --- |
| I | Completed indicator (status only) | 0.806 (0.773–0.835) | – | – | – |
| I | Ordinal status score (status only) | 0.875 (0.844–0.900) | – | – | – |
| I | Tabular: + registry protocol | 0.683 (0.640–0.723) | 0.602 (0.513–0.685) | 0.594 (0.520–0.663) | 0.718 (0.676–0.756) |
| I | Tabular: all five scales | 0.595 (0.550–0.638) | 0.578 (0.490–0.660) | 0.550 (0.475–0.622) | 0.624 (0.580–0.667) |
| I | Adapted LLM, standalone | 0.656 (0.612–0.698) | 0.617 (0.530–0.698) | 0.579 (0.500–0.654) | 0.641 (0.597–0.683) |
| I | Tabular hybrid | 0.681 (0.638–0.721) | 0.595 (0.506–0.679) | 0.586 (0.512–0.657) | 0.729 (0.687–0.766) |
| I | HINT | 0.564 (0.519–0.608) | 0.504 (0.426–0.582) | 0.502 (0.432–0.572) | 0.599 (0.554–0.642) |
| I | Stack, unfiltered | 0.694 (0.651–0.734) | 0.626 (0.540–0.704) | 0.595 (0.521–0.666) | 0.718 (0.677–0.756) |
| I | Stack, primary | 0.685 (0.642–0.725) | 0.626 (0.542–0.703) | 0.592 (0.518–0.663) | 0.695 (0.652–0.734) |
| II | Completed indicator (status only) | 0.731 (0.709–0.752) | – | – | – |
| II | Ordinal status score (status only) | 0.788 (0.767–0.809) | – | – | – |
| II | Tabular: + registry protocol | 0.708 (0.683–0.732) | 0.668 (0.631–0.704) | 0.646 (0.612–0.679) | 0.763 (0.739–0.785) |
| II | Tabular: all five scales | 0.651 (0.624–0.676) | 0.599 (0.560–0.637) | 0.589 (0.554–0.624) | 0.736 (0.711–0.759) |
| II | Adapted LLM, standalone | 0.700 (0.675–0.725) | 0.673 (0.635–0.709) | 0.666 (0.632–0.699) | 0.652 (0.624–0.678) |
| II | Tabular hybrid | 0.708 (0.683–0.732) | 0.668 (0.631–0.704) | 0.646 (0.612–0.679) | 0.763 (0.739–0.785) |
| II | HINT | 0.646 (0.619–0.672) | 0.617 (0.577–0.656) | 0.598 (0.562–0.633) | 0.711 (0.685–0.735) |
| II | Stack, unfiltered | 0.751 (0.727–0.774) | 0.720 (0.684–0.753) | 0.702 (0.669–0.733) | 0.750 (0.726–0.773) |
| II | Stack, primary | 0.748 (0.724–0.770) | 0.716 (0.679–0.749) | 0.696 (0.664–0.727) | 0.749 (0.725–0.771) |
| III | Completed indicator (status only) | 0.712 (0.680–0.742) | – | – | – |
| III | Ordinal status score (status only) | 0.747 (0.713–0.779) | – | – | – |
| III | Tabular: + registry protocol | 0.747 (0.713–0.777) | 0.733 (0.680–0.781) | 0.727 (0.682–0.768) | 0.784 (0.754–0.811) |
| III | Tabular: all five scales | 0.718 (0.684–0.750) | 0.702 (0.645–0.753) | 0.694 (0.647–0.738) | 0.776 (0.745–0.805) |
| III | Adapted LLM, standalone | 0.789 (0.757–0.817) | 0.738 (0.686–0.784) | 0.751 (0.708–0.790) | 0.658 (0.619–0.694) |
| III | Tabular hybrid | 0.755 (0.722–0.785) | 0.740 (0.685–0.789) | 0.730 (0.684–0.771) | 0.804 (0.774–0.830) |
| III | HINT | 0.721 (0.685–0.754) | 0.704 (0.646–0.756) | 0.701 (0.652–0.745) | 0.751 (0.716–0.783) |
| III | Stack, unfiltered | 0.824 (0.794–0.850) | 0.804 (0.756–0.845) | 0.808 (0.768–0.843) | 0.743 (0.711–0.774) |
| III | Stack, primary | 0.823 (0.794–0.850) | 0.803 (0.754–0.844) | 0.806 (0.765–0.841) | 0.751 (0.718–0.781) |

**Supplementary Table 5. Later-period cohort (start 2021–2025).** AUROC (95% CI) on all labelled trials, completed trials, rule-labelled (tier 1) trials, and excluding withdrawn trials; Brier and ECE on all labelled trials. The stack's tabular input is the biology-only ensemble. Base-LLM values are available only as aggregate AUROCs in the archived reports (no per-trial predictions) and are therefore not analysed: phase I 0.484, phase II 0.443, phase III 0.616 (zero-shot).

| Phase | Model | All labelled ($n$/events) | Completed only | Rule-labelled only | Excl. withdrawn | Brier | ECE |
| --- | --- | --- | --- | --- | --- | --- | --- |
| I | Adapted LLM, standalone | 0.448 (0.233–0.684) 32/8 | n/a (one class) | 0.529 (0.189–0.845) | 0.429 | 0.587 | 0.646 |
| I | Tabular: all five scales (biology only) | 0.406 (0.209–0.639) 32/8 | n/a (one class) | 0.338 (0.118–0.661) | 0.399 | 0.296 | 0.302 |
| I | Stack, fine-tuned LLM | 0.422 (0.200–0.681) 32/8 | n/a (one class) | 0.382 (0.114–0.748) | 0.417 | 0.344 | 0.391 |
| II | Adapted LLM, standalone | 0.524 (0.404–0.642) 119/32 | 0.559 (0.392–0.714) | 0.542 (0.396–0.681) | 0.503 | 0.525 | 0.568 |
| II | Tabular: all five scales (biology only) | 0.646 (0.517–0.756) 119/32 | 0.545 (0.382–0.699) | 0.671 (0.509–0.801) | 0.625 | 0.246 | 0.252 |
| II | Stack, fine-tuned LLM | 0.649 (0.521–0.758) 119/32 | 0.582 (0.417–0.732) | 0.640 (0.479–0.775) | 0.631 | 0.252 | 0.269 |
| III | Adapted LLM, standalone | 0.721 (0.639–0.790) 171/95 | 0.635 (0.507–0.747) | 0.700 (0.597–0.787) | 0.708 | 0.308 | 0.293 |
| III | Tabular: all five scales (biology only) | 0.702 (0.620–0.774) 171/95 | 0.704 (0.595–0.794) | 0.673 (0.567–0.764) | 0.707 | 0.231 | 0.117 |
| III | Stack, fine-tuned LLM | 0.772 (0.694–0.835) 171/95 | 0.782 (0.677–0.860) | 0.758 (0.658–0.836) | 0.780 | 0.226 | 0.160 |

Paired comparisons (DeLong): phase I LoRA stack vs biology tabular +0.016 (-0.208 to +0.239), $p = 0.891$; phase I LoRA zero-shot vs biology tabular +0.042 (-0.275 to +0.358), $p = 0.796$; phase II LoRA stack vs biology tabular +0.003 (-0.085 to +0.091), $p = 0.949$; phase II LoRA zero-shot vs biology tabular -0.122 (-0.272 to +0.029), $p = 0.113$; phase III LoRA stack vs biology tabular +0.070 (+0.004 to +0.136), $p = 0.039$; phase III LoRA zero-shot vs biology tabular +0.019 (-0.077 to +0.114), $p = 0.703$.

**Supplementary Table 6. Validation recovery and refit sensitivity.** Recovery counts refer to all validation records before exclusion. Filtered records are those retained for integration. Differences are primary minus comparator on the same test records, with pointwise paired DeLong 95% intervals. The two recovery routes are not interchangeable evidence of dossier identity.

| Validation responses | Phase I | Phase II | Phase III |
| --- | ---: | ---: | ---: |
| All responses | 117 | 446 | 344 |
| Exact input-state match | 23 | 72 | 91 |
| Identifier and mode fallback | 94 | 374 | 253 |
| Excluded for exposure | 42 | 51 | 13 |
| Retained (successes) | 75 (44) | 395 (179) | 331 (224) |

| Phase | Comparator | $\Delta$AUROC (95% CI) | $\Delta$Brier | $\Delta$ECE |
| --- | --- | ---: | ---: | ---: |
| I | Stage 3A hybrid | +0.0044 (-0.0251 to +0.0340) | -0.0022 | +0.0102 |
| I | Unfiltered stack | -0.0087 (-0.0202 to +0.0027) | +0.0016 | -0.0069 |
| II | Stage 3A hybrid | +0.0394 (+0.0274 to +0.0513) | -0.0140 | -0.0149 |
| II | Unfiltered stack | -0.0038 (-0.0058 to -0.0019) | +0.0014 | +0.0024 |
| III | Stage 3A hybrid | +0.0687 (+0.0491 to +0.0883) | -0.0264 | -0.0331 |
| III | Unfiltered stack | -0.0005 (-0.0021 to +0.0010) | +0.0006 | -0.0003 |

**Supplementary Table 7. Feature families, sources and time validity.** “Can change after start” indicates whether the value used could reflect information that became available after the trial began. The full tabular model also included a training-reduced PubMedBERT representation of the protocol summary. Audit: registry version audit of 36 test trials (Supplementary Note 2).

| Family | Variables | Source, retrieval | Can change after start | Assessment |
| --- | --- | --- | --- | --- |
| Scale 1 molecular | RDKit descriptors; Morgan fingerprint SVD (train-fitted) | TOP SMILES | No | Low risk |
| Scale 2 protein | ESM-2 SVD (train-fitted); four target success priors (train labels, leave-one-out) | ChEMBL mapping, 2026 | Mapping only | Low risk; mapping coverage may favour well-studied targets |
| Scale 3 pathway/PPI | Reactome pathway count; STRING degree, mean score | Reactome, STRING, 2026 | Yes (knowledge growth) | Moderate; knowledge accrues for successful targets |
| Scale 4 safety | Open Targets safety liabilities; gnomAD LoF o/e | Open Targets 2026; gnomAD | Liabilities yes | Moderate |
| Scale 5 genetics/clinical | Tractability; target–disease genetic match; ICD-10 prior (train, leave-one-out); eligibility complexity; PubMedBERT text SVD | Open Targets 2026; TOP text | Tractability yes | High for tractability (approved/clinical categories) |
| Registry protocol: design (13) | Randomised; double-or-more blinding; parallel; single group; control arm; log arms; industry sponsor; NIH/federal/other; DMC; healthy volunteers; age-bound indicators; treatment purpose | ClinicalTrials.gov v2 current record, 2026 | Rarely | Audit: randomisation, masking, purpose 0/36 changed; arms 5/36 (decreases, mostly stopped trials); DMC 2/36 |
| Registry protocol: counts (5) | Log primary outcomes; log secondary outcomes; log locations; multicentre; log countries | As above | Yes | Audit: sites 25/36 (15/18 completed, 10/18 stopped); countries 16/36; secondary outcomes 14/36; differential by outcome |
| Registry protocol: sponsor (2) | Sponsor success rate (train, leave-one-out); log sponsor trial count | As above; current sponsor name | Yes (name) | Audit: sponsor name 7/36 (acquisitions); removing sponsor history together with operational fields changed tabular discrimination (Supplementary Table 9) |
| Language-model dossier | NCT ID; phase; diseases; drugs; targets with mechanism; eligibility text; scale 3–5 summary; protocol summary including site count | As above | Inherits above | High (identifier may enable memorisation; inherits protocol and tractability risks); input sensitivity in main Table 3 |

**Supplementary Table 8. Outcome-labeller agreement with TOP labels (phase I test, $n = 627$).** Wilson 95% intervals. Development agreement: the rules were refined after an earlier comparison on the same trials.

| Tier | Labelled (coverage) | Accuracy | Sensitivity | Specificity | $\kappa$ | Majority-class acc. |
| --- | :---: | :---: | :---: | :---: | :---: | :---: |
| Rule tier | 133 (21.2%) | 0.955 (0.905–0.979) | 0.84 (0.65–0.94) | 0.98 (0.93–0.99) | 0.848 | 0.812 |
| Language-model tier | 49 (7.8%) | 0.959 (0.863–0.989) | 0.88 (0.53–0.98) | 0.98 (0.87–1.00) | 0.851 | 0.837 |
| Combined | 182 (29.0%) | 0.956 (0.916–0.978) | 0.85 (0.69–0.93) | 0.98 (0.94–0.99) | 0.848 | 0.819 |

**Supplementary Table 9. Time-sensitivity of protocol features in a CPU re-implementation of the tabular component (post hoc).** Top: AUROC (DeLong 95% CI) and Brier score on the TOP test split. Retained protocol fields exclude numbers of primary and secondary outcomes, sites and countries, the multicentre flag and the two sponsor variables. Bottom: paired DeLong contrasts; $p_{\mathrm{Holm}}$ adjusted within the pre-declared family. The re-implementation approximates the archived protocol-augmented model (archived AUROC 0.683, 0.708, 0.747).

| Model | Phase I | Phase II | Phase III |
| --- | --- | --- | --- |
| Clinical | 0.587 (0.542–0.630); 0.242 | 0.628 (0.601–0.654); 0.237 | 0.700 (0.664–0.734); 0.176 |
| Clinical + biology | 0.597 (0.552–0.641); 0.242 | 0.635 (0.609–0.661); 0.236 | 0.701 (0.665–0.735); 0.177 |
| Clinical + retained protocol | 0.651 (0.606–0.693); 0.230 | 0.666 (0.640–0.691); 0.230 | 0.711 (0.675–0.745); 0.176 |
| Clinical + all protocol | 0.674 (0.630–0.715); 0.228 | 0.681 (0.655–0.706); 0.225 | 0.729 (0.694–0.760); 0.168 |
| Clinical + biology + core design (no arms, DMC) | 0.659 (0.615–0.701); 0.230 | 0.666 (0.640–0.691); 0.232 | 0.719 (0.683–0.753); 0.173 |
| Clinical + biology + retained protocol | 0.664 (0.620–0.705); 0.229 | 0.671 (0.645–0.696); 0.229 | 0.720 (0.684–0.753); 0.174 |
| Clinical + biology + retained protocol + sponsor | 0.683 (0.639–0.723); 0.226 | 0.683 (0.657–0.708); 0.224 | 0.725 (0.690–0.758); 0.169 |
| Clinical + biology + protocol without sites/countries | 0.676 (0.633–0.717); 0.228 | 0.681 (0.655–0.706); 0.225 | 0.727 (0.692–0.759); 0.169 |
| Clinical + biology + all protocol | 0.684 (0.641–0.724); 0.225 | 0.683 (0.657–0.708); 0.224 | 0.733 (0.699–0.765); 0.167 |
| Contrast (family) | $\Delta$AUROC (95% CI); $p$; $p_{\mathrm{Holm}}$ | | |
| biology + all protocol vs biology + retained protocol (primary) | 0.020 (0.003 to 0.037); 0.018; 0.091 | 0.012 (0.001 to 0.024); 0.036; 0.144 | 0.013 (0.001 to 0.026); 0.040; 0.144 |
| biology + all protocol vs biology + protocol without sites/countries (primary) | 0.008 (0.002 to 0.014); 0.010; 0.062 | 0.002 ($-0.001$ to 0.005); 0.220; 0.220 | 0.006 (0.002 to 0.011); 0.005; 0.034 |
| biology + retained protocol vs biology (primary) | 0.067 (0.022 to 0.112); 0.004; 0.030 | 0.036 (0.016 to 0.055); $<$0.001; 0.002 | 0.019 ($-0.004$ to 0.041); 0.102; 0.204 |
| biology + core design (no arms, DMC) vs biology (secondary) | 0.062 (0.017 to 0.107); 0.007; 0.041 | 0.030 (0.013 to 0.048); $<$0.001; 0.005 | 0.018 ($-0.005$ to 0.040); 0.125; 0.376 |
| biology + all protocol vs biology (secondary) | 0.087 (0.040 to 0.134); $<$0.001; 0.002 | 0.048 (0.026 to 0.070); $<$0.001; $<$0.001 | 0.032 (0.009 to 0.056); 0.008; 0.041 |
| biology + all protocol vs biology + retained protocol + sponsor (secondary) | 0.001 ($-0.009$ to 0.011); 0.788; 1.000 | 0.001 ($-0.006$ to 0.008); 0.884; 1.000 | 0.008 (0.001 to 0.015); 0.019; 0.076 |
| biology vs clinical (biology) | 0.010 ($-0.016$ to 0.037); 0.435; 1.000 | 0.008 ($-0.001$ to 0.016); 0.071; 0.567 | 0.001 ($-0.009$ to 0.010); 0.891; 1.000 |
| biology + all protocol vs all protocol (biology) | 0.010 ($-0.002$ to 0.021); 0.089; 0.621 | 0.002 ($-0.003$ to 0.007); 0.395; 1.000 | 0.005 ($-0.002$ to 0.011); 0.157; 0.626 |
| biology + retained protocol vs retained protocol (biology) | 0.013 ($-0.003$ to 0.028); 0.102; 0.621 | 0.005 ($-0.001$ to 0.011); 0.090; 0.621 | 0.009 ($-0.000$ to 0.018); 0.063; 0.567 |

**Supplementary Table 10. Reassessment of the target-biology increment (tabular model with all biology scales versus molecular + clinical model).** Paired DeLong analysis of archived predictions. Minimal detectable difference (MDD) $= 2.80\times$SE (80% power, two-sided $\alpha = 0.05$). Holm-3, adjustment over the three phases; Holm-36, adjustment over all 36 TOP comparisons (Supplementary Table 2). Pooled estimate (inverse-variance, fixed effect) is exploratory. Calibration metrics for the model without and with biology.

| | Phase I | Phase II | Phase III | Pooled |
| --- | --- | --- | --- | --- |
| $\Delta$AUROC (95% CI) | $-0.002$ ($-0.030$ to 0.026) | 0.011 (0.001 to 0.020) | 0.007 ($-0.002$ to 0.016) | 0.008 (0.002 to 0.015) |
| $p$ (two-sided) | 0.881 | 0.033 | 0.123 | 0.013 |
| $p$ (one-sided, biology improves) | 0.560 | 0.016 | 0.061 | – |
| $p$ Holm-3 (two-sided) | 0.881 | 0.098 | 0.245 | – |
| $p$ Holm-36 (Supplementary Table 2) | 1.000 | 0.455 | 1.000 | – |
| Heterogeneity (Cochran's $Q$, $p$) | – | – | – | 0.81, 0.668 |
| SE of paired difference | 0.0143 | 0.0050 | 0.0046 | – |
| MDD (80% power) | 0.040 | 0.014 | 0.013 | – |
| Power to detect $\Delta = 0.01$ | 0.11 | 0.52 | 0.58 | – |
| Power to detect $\Delta = 0.02$ | 0.29 | 0.98 | 0.99 | – |
| Power to detect $\Delta = 0.03$ | 0.55 | 1.00 | 1.00 | – |
| Target mapped, % (label 0 / label 1) | 63.2 (66.4 / 60.5) | 49.9 (54.2 / 46.5) | 54.2 (48.4 / 56.1) | – |
| Oncology records, % | 45.6 | 38.3 | 18.1 | – |
| Brier, without / with biology | 0.243 / 0.242 | 0.233 / 0.231 | 0.176 / 0.175 | – |
| ECE, without / with biology | 0.049 / 0.045 | 0.035 / 0.035 | 0.088 / 0.084 | – |
| Calibration slope, without / with | 0.70 / 0.71 | 1.16 / 1.25 | 1.13 / 1.14 | – |
| Single scale: + protein (scale 2), $\Delta$ ($p$) | $-0.021$ (0.062) | 0.003 (0.518) | 0.006 (0.148) | – |
| Single scale: + pathway/network (3), $\Delta$ ($p$) | $-0.010$ (0.384) | 0.002 (0.645) | 0.005 (0.291) | – |
| Single scale: + safety/LoF (4), $\Delta$ ($p$) | $-0.010$ (0.476) | 0.003 (0.485) | 0.006 (0.161) | – |

**Supplementary Table 11. Label construction, selection and status diagnostics (TOP test split).** Registry stop reasons and status as distributed with the benchmark (February 2021); current status and dates from ClinicalTrials.gov records retrieved in 2026. Rule keywords: “lack of efficacy”, “efficacy concern” or “accrual” (the benchmark’s fallback rule for trials without a commercial label). Pair decomposition: concordance of the original unfiltered stack within success–failure pairs sharing or differing in status group (completed; terminated, withdrawn or suspended; other) (post hoc).

| | Phase I | Phase II | Phase III |
| --- | --- | --- | --- |
| Labelled failures | 280 | 736 | 287 |
| with rule keyword in stop reason | 96 (34%) | 210 (29%) | 22 (8%) |
| registered as stopped | 213 | 435 | 131 |
| Labelled successes with rule keyword | 2 | 2 | 0 |
| Median months start to primary completion, test completed | 15.5 | 16.7 | 18.0 |
| test stopped | 18.6 | 19.8 | 23.9 |
| training and validation (all) | 27.0 | 24.9 | 24.0 |
| Ongoing/unknown in 2021, $n$ | 81 | 237 | 172 |
| labelled success, now completed | 42 | 100 | 95 |
| labelled success, now stopped | 0 | 6 | 3 |
| labelled failure, now completed | 8 | 32 | 21 |
| Success rate, all / completed only | 0.553 / 0.846 | 0.555 / 0.749 | 0.750 / 0.858 |
| Industry sponsor, completed / not completed | 0.72 / 0.32 | 0.74 / 0.33 | 0.90 / 0.71 |
| Target mapped, completed / not completed | 0.57 / 0.70 | 0.42 / 0.61 | 0.53 / 0.58 |
| Stack AUROC for completed status | 0.718 | 0.750 | 0.743 |
| Pairs differing in status, % | 82.8 | 71.5 | 63.0 |
| Stack concordance, pairs sharing / differing in status | 0.627 / 0.708 | 0.720 / 0.764 | 0.803 / 0.836 |
| HINT concordance, pairs sharing / differing in status | 0.528 / 0.572 | 0.615 / 0.658 | 0.698 / 0.734 |

**Supplementary Table 12. Dependence among TOP test records (post hoc).** Stack analyses use the original unfiltered fit. Clusters: identical drug set; lead sponsor (current record); first three-character ICD-10 code; connected components of records sharing a drug set or sponsor. Ratio: cluster-bootstrap SE of the paired AUROC difference divided by the DeLong SE (2,000 replicates). Pooled values across phases (records versus one record per trial) are descriptive only.

| | Phase I | Phase II | Phase III |
| --- | --- | --- | --- |
| Drug-set clusters (largest) | 596 (4) | 1451 (13) | 989 (11) |
| Sponsor clusters (largest) | 368 (14) | 810 (38) | 417 (44) |
| ICD-10 block clusters (largest) | 167 (39) | 262 (96) | 219 (61) |
| Drug–sponsor components (largest) | 347 (36) | 693 (417) | 399 (175) |
| SE ratio range, stack vs HINT | 1.01–1.17 | 1.05–1.18 | 1.05–1.31 |
| SE ratio range, stack vs hybrid | 1.01–1.11 | 0.95–1.11 | 1.04–1.36 |
| SE ratio range, biology increment | 0.86–1.07 | 0.97–1.05 | 1.12–1.68 |
| Lower 95% limit, biology increment (range) | $-0.0328$ to $-0.0271$ | 0.0004 to 0.0007 | $-0.0063$ to $-0.0030$ |
| Pooled: records / unique trials | 3427 / 3165 (524 records from trials in two phase files; 0 label conflicts) | | |
| Pooled stack AUROC: records / one record per trial | 0.782 / 0.790; SE 0.0079 (DeLong) vs 0.0086 (trial-cluster bootstrap) | | |

**Supplementary Table 13. Primary stack and HINT by therapeutic area.** Values are AUROCs with pointwise 95% DeLong intervals. Differences are descriptive and computed before rounding. Oncology includes any code C00–D49. Chapter groups use the first listed code and require at least 100 records in a phase. These groups overlap the any-code analysis.

| Phase | Group | $n$ (successes) | Primary stack | HINT | Difference |
| --- | --- | ---: | --- | --- | --- |
| I | All records | 627 (347) | 0.685 (0.642–0.725) | 0.564 (0.519–0.608) | +0.121 |
| I | Oncology | 286 (125) | 0.653 (0.586–0.714) | 0.486 (0.419–0.554) | +0.167 |
| I | Non-oncology | 341 (222) | 0.672 (0.608–0.730) | 0.523 (0.460–0.585) | +0.149 |
| I | Neoplasms | 259 (115) | 0.662 (0.592–0.725) | 0.501 (0.430–0.572) | +0.161 |
| II | All records | 1654 (918) | 0.748 (0.724–0.770) | 0.646 (0.619–0.672) | +0.102 |
| II | Oncology | 633 (284) | 0.698 (0.656–0.737) | 0.552 (0.506–0.597) | +0.146 |
| II | Non-oncology | 1021 (634) | 0.759 (0.728–0.787) | 0.643 (0.608–0.677) | +0.115 |
| II | Neoplasms | 574 (263) | 0.694 (0.650–0.735) | 0.544 (0.497–0.591) | +0.150 |
| II | Endocrine, metabolic | 135 (101) | 0.717 (0.594–0.814) | 0.614 (0.492–0.723) | +0.103 |
| II | Nervous system | 122 (63) | 0.794 (0.704–0.863) | 0.573 (0.469–0.671) | +0.222 |
| II | Infectious | 101 (65) | 0.818 (0.717–0.889) | 0.666 (0.540–0.772) | +0.153 |
| III | All records | 1146 (859) | 0.823 (0.794–0.850) | 0.721 (0.685–0.754) | +0.103 |
| III | Oncology | 207 (127) | 0.802 (0.734–0.855) | 0.655 (0.575–0.726) | +0.147 |
| III | Non-oncology | 939 (732) | 0.821 (0.785–0.852) | 0.717 (0.674–0.756) | +0.104 |
| III | Neoplasms | 186 (108) | 0.791 (0.719–0.848) | 0.625 (0.541–0.702) | +0.166 |
| III | Endocrine, metabolic | 177 (160) | 0.769 (0.630–0.867) | 0.582 (0.428–0.722) | +0.186 |
| III | Nervous system | 115 (71) | 0.762 (0.652–0.846) | 0.781 (0.674–0.861) | -0.019 |
| III | Infectious | 133 (118) | 0.794 (0.604–0.907) | 0.695 (0.533–0.819) | +0.099 |

**Supplementary Table 14. Pairwise reordering and outcome-label enrichment at fixed selection capacity (post hoc).** Top: all within-phase success–failure pairs, strict corrections and reversals, and the net AUROC difference including half credit for ties. Bottom: number of desired labels among the highest-scored or lowest-scored records at 25% and 50% capacity. Differences are percentage points with unadjusted 95% paired bootstrap intervals. These are retrospective comparisons of the primary refit and fixed hybrid scores, not a clinical utility assessment.

| Phase | Pairs | Corrected | Reversed | $\Delta$AUROC |
| --- | ---: | ---: | ---: | ---: |
| I | 97,160 | 9,837 | 9,406 | 0.0044 |
| II | 675,648 | 55,579 | 28,970 | 0.0394 |
| III | 246,533 | 27,378 | 10,445 | 0.0687 |

| Phase | Selection | Capacity | Hybrid | Stack | Difference (95% CI) | Expected at random (%) |
| --- | --- | ---: | --- | --- | --- | ---: |
| I | High: success | 157 | 117/157 (74.5%) | 115/157 (73.2%) | -1.3 (-8.3 to 5.7) | 55.3 |
| I | Low: failure | 157 | 101/157 (64.3%) | 103/157 (65.6%) | 1.3 (-5.1 to 7.6) | 44.7 |
| I | High: success | 314 | 216/314 (68.8%) | 220/314 (70.1%) | 1.3 (-2.5 to 4.1) | 55.3 |
| I | Low: failure | 314 | 183/314 (58.3%) | 186/314 (59.2%) | 1.0 (-2.5 to 4.1) | 44.7 |
| II | High: success | 414 | 339/414 (81.9%) | 355/414 (85.7%) | 3.9 (0.7 to 6.3) | 55.5 |
| II | Low: failure | 414 | 270/414 (65.2%) | 288/414 (69.6%) | 4.3 (1.2 to 7.7) | 44.5 |
| II | High: success | 827 | 573/827 (69.3%) | 609/827 (73.6%) | 4.4 (2.4 to 5.9) | 55.5 |
| II | Low: failure | 827 | 482/827 (58.3%) | 518/827 (62.6%) | 4.4 (2.4 to 5.9) | 44.5 |
| III | High: success | 287 | 267/287 (93.0%) | 275/287 (95.8%) | 2.8 (0.7 to 5.2) | 75.0 |
| III | Low: failure | 287 | 136/287 (47.4%) | 171/287 (59.6%) | 12.2 (7.7 to 17.1) | 25.0 |
| III | High: success | 573 | 522/573 (91.1%) | 529/573 (92.3%) | 1.2 (-0.5 to 3.3) | 75.0 |
| III | Low: failure | 573 | 236/573 (41.2%) | 243/573 (42.4%) | 1.2 (-0.5 to 3.3) | 25.0 |

Confidence-gated borderline band analysis. For each phase and threshold $\tau$, the number and proportion of test records with $|2\hat{p} - 1| < \tau$, their accuracy and within-band AUROC, correction and reversal rates within the band, and the share of all pairwise reversals involving at least one borderline record.

| Phase ($N$) | $\tau$ | Borderline $n$ (%) | Border Acc | Within-band | Corr / Rev | % All Rev |
| --- | --- | ---: | ---: | ---: | ---: | ---: |
| Phase I (627) | 0.2 | 198 (31.6%) | 54.5% | 0.575 | 16.1% / 16.6% | 47.5% |
| | 0.3 | 318 (50.7%) | 57.5% | 0.612 | 12.6% / 13.2% | 71.2% |
| | 0.4 | 412 (65.7%) | 59.5% | 0.630 | 12.3% / 11.8% | 84.2% |
| Phase II (1,654) | 0.2 | 502 (30.4%) | 54.2% | 0.552 | 22.3% / 12.8% | 55.8% |
| | 0.3 | 729 (44.1%) | 58.0% | 0.613 | 20.0% / 9.7% | 70.8% |
| | 0.4 | 984 (59.5%) | 59.9% | 0.631 | 15.5% / 7.9% | 85.4% |
| Phase III (1,146) | 0.2 | 180 (15.7%) | 57.8% | 0.636 | 30.9% / 14.1% | 35.1% |
| | 0.3 | 275 (24.0%) | 57.5% | 0.604 | 24.0% / 15.3% | 48.3% |
| | 0.4 | 373 (32.5%) | 61.9% | 0.674 | 24.1% / 11.6% | 57.6% |

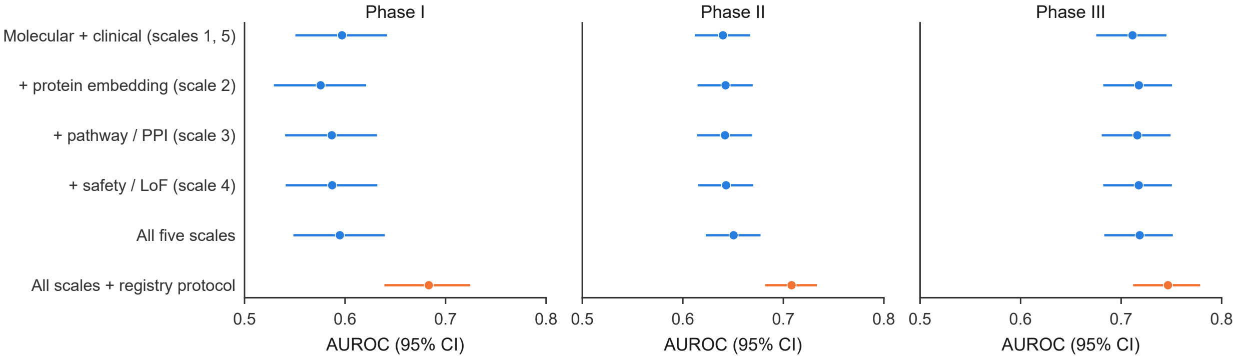


**Supplementary Figure 1. Feature-scale ablation of the tabular ensemble.** AUROC with DeLong 95% CI on the TOP test split as successive biological feature blocks are added to the molecular and clinical model, when all five scales are used, and when registry protocol features are added.

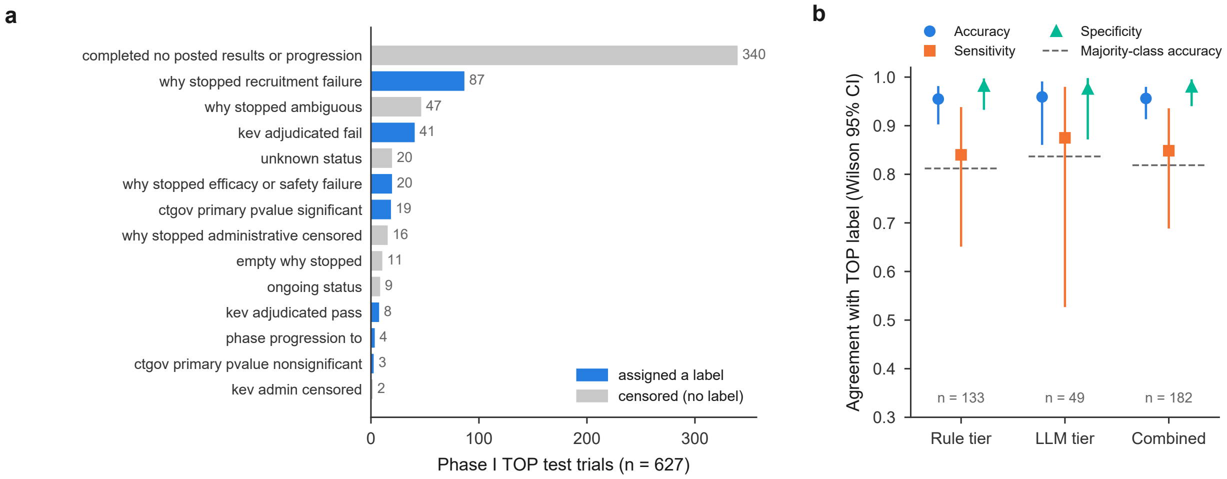


**Supplementary Figure 2. Outcome-labeller audit on the phase I TOP test set.** **a**, Labelling outcome by reason; blue bars received a label, grey bars were censored. **b**, Agreement with TOP labels by tier with Wilson 95% intervals; dashed lines show the majority-class accuracy within each labelled subset.

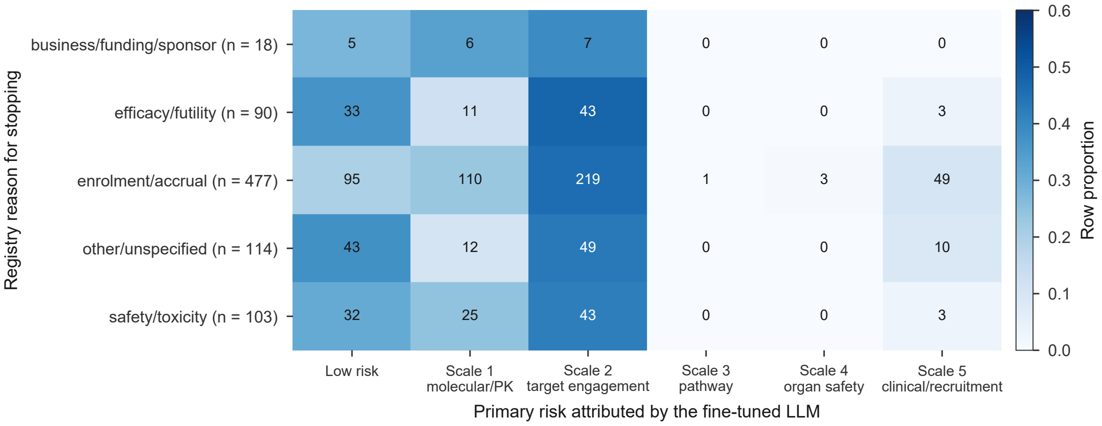


**Supplementary Figure 3. Language-model primary risk attribution versus registry stop reason.** Stopped TOP test trials across phases ($n = 802$). Cells give counts; shading gives row proportions. Stop reasons were grouped by keyword rules. Among 103 trials stopped for safety or toxicity, 25 were attributed to molecular or organ-safety risk; among 477 stopped for poor accrual, 49 were attributed to clinical or recruitment risk. The language model was not trained on risk categories, and these attributions are not explanations.

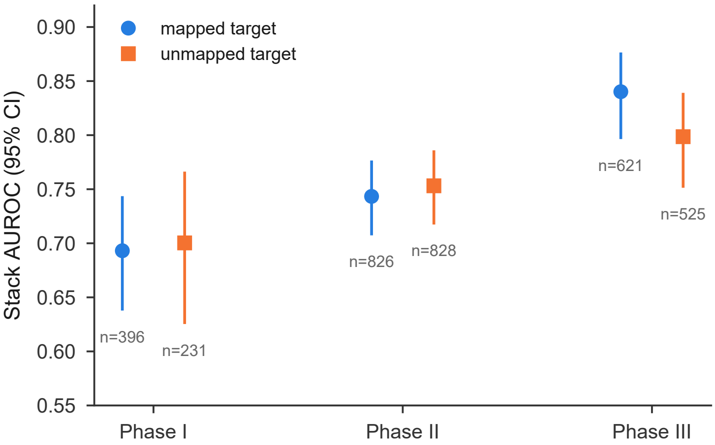


**Supplementary Figure 4. Stack discrimination for trials with and without a mapped protein target, within phase.** Stack results use the original unfiltered fit. AUROC with DeLong 95% CI.

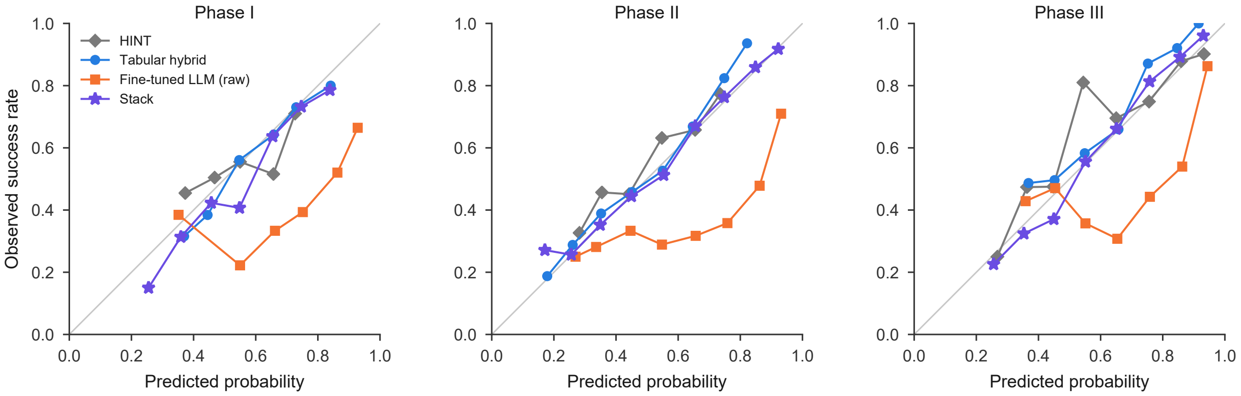


**Supplementary Figure 5. Calibration of comparator models.** Stack results use the original unfiltered fit. Reliability curves (ten equal-width bins with at least ten trial records; smaller bins are omitted, unlike the main reliability display) for HINT, the tabular hybrid, the fine-tuned language model before stacking and the stack.

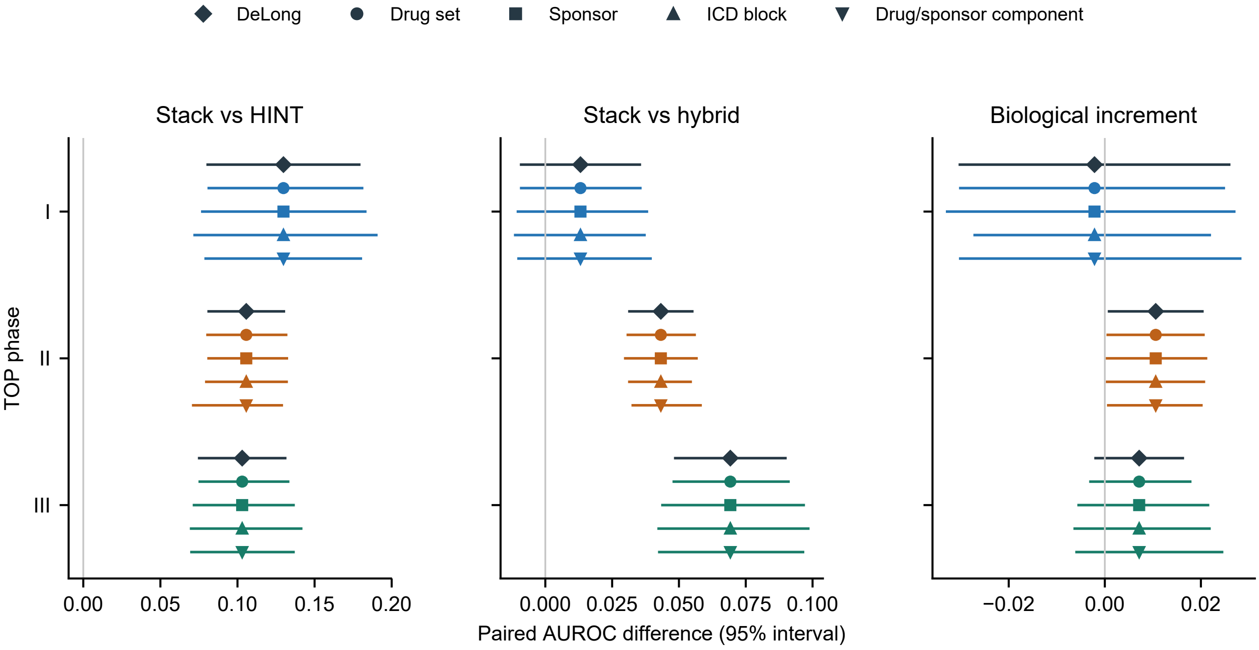


**Supplementary Figure 6. Sensitivity of paired contrasts to dependence among test records (post hoc).** Stack results use the original unfiltered fit. Black: DeLong 95% CI assuming independent records. Coloured: cluster-bootstrap 95% CI (2,000 replicates) resampling identical drug sets, lead sponsors, three-character ICD-10 codes, or connected components of records sharing a drug set or sponsor. Summary ratios in Supplementary Table 12.

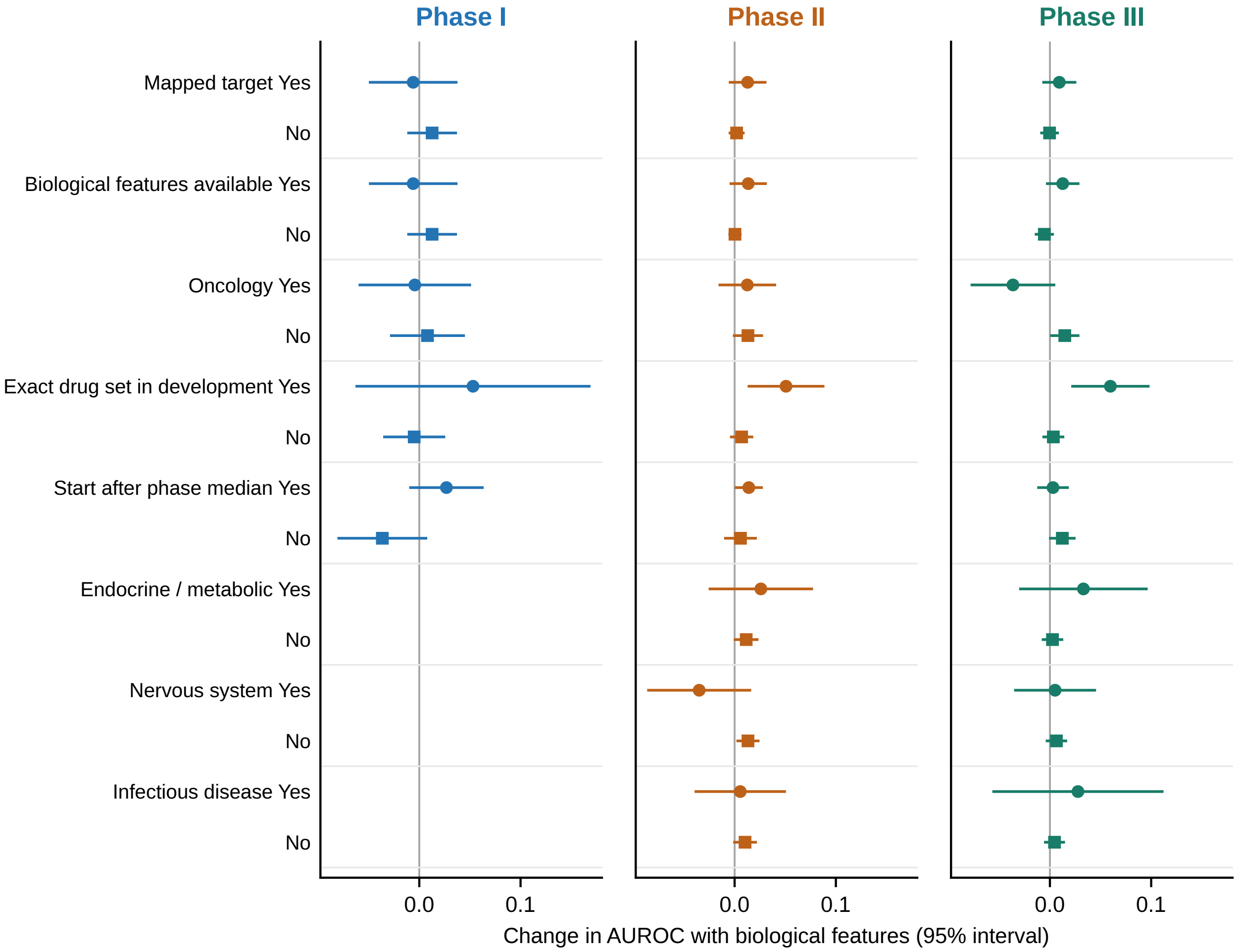


**Supplementary Figure 7. Target-biology increment in all pre-declared strata (exploratory).** Paired DeLong 95% CI for the change in AUROC when target-biology features are added to the molecular and clinical tabular model, within each stratum (circles) and its complement (squares). Blank rows indicate that a stratum-specific comparison was unavailable. The plotted chapter strata supplement the any-code oncology stratum; the separate first-code chapter analysis is in Supplementary Table 13. Strata were fixed before inspection; with five to eight strata per phase, some nominally significant differences are expected by chance.

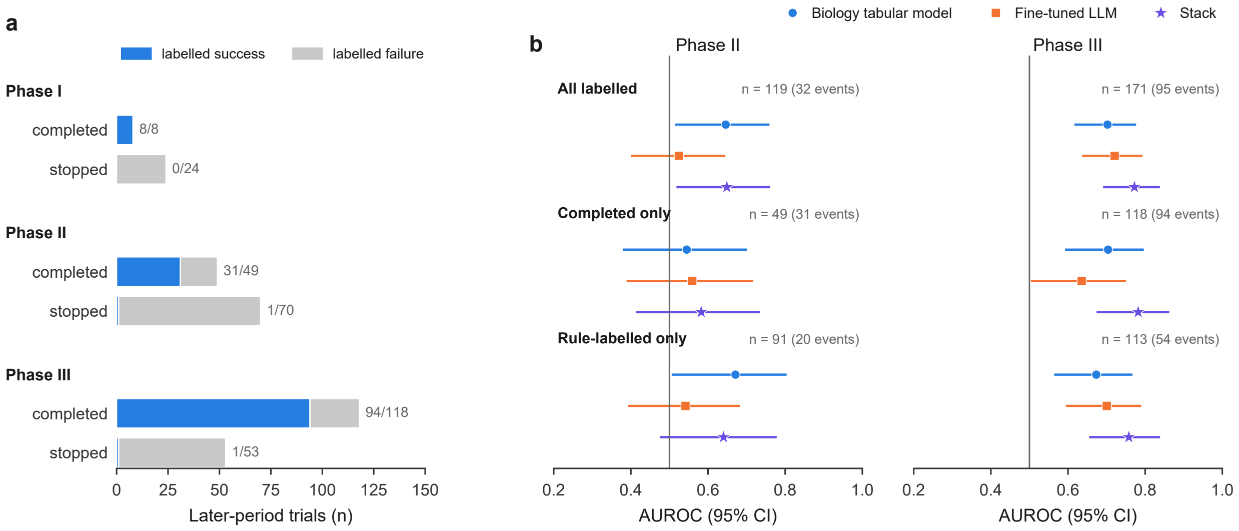



**Supplementary Figure 8. Later-period retrospective cohort (trials starting 2021–2025).** **a**, Trials by final registry status and label (rule-based and language-model-adjudicated labels). **b**, AUROC with DeLong 95% CI in phases II and III for the biology-only tabular ensemble, the fine-tuned language model and the stack, on all labelled trials, completed trials only and rule-labelled (tier 1) trials only. Phase I ($n = 32$, 8 successes) is omitted from **b** because estimates were imprecise (Supplementary Table 5). All eight completed phase I records have positive labels, so within-completed AUROC is undefined; four of the positive labels are disputed.

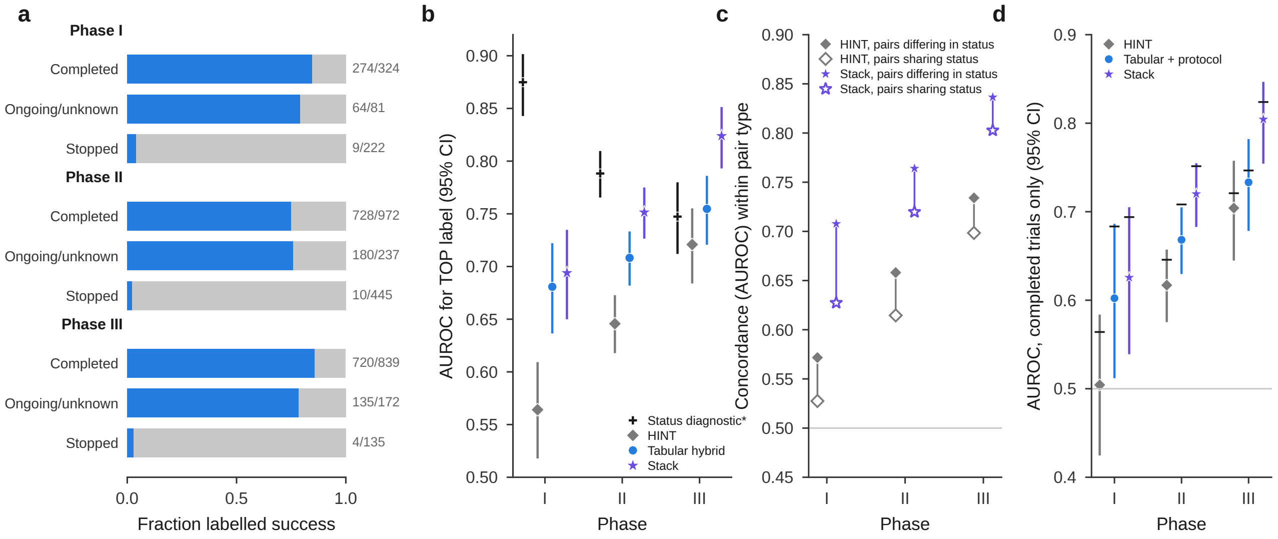



**Supplementary Figure 9. What the TOP label measures.** Stack results use the original unfiltered fit. **a**, Test records by registry status group (as of February 2021) and label; numbers give labelled successes over records. **b**, AUROC (95% CI) for the TOP label of an ordinal registry-status score (post-outcome diagnostic, not a model input; stopped, ongoing or unknown, completed), HINT, the tabular hybrid and Murshid804. **c**, Concordance of HINT and Murshid804 computed separately for success–failure pairs whose registry status group differs (filled) or is shared (open) (post hoc). **d**, AUROC (95% CI) among test trials registered as completed (phase I, 324 trials; phase II, 972; phase III, 839); black ticks show each model's AUROC on all test records.

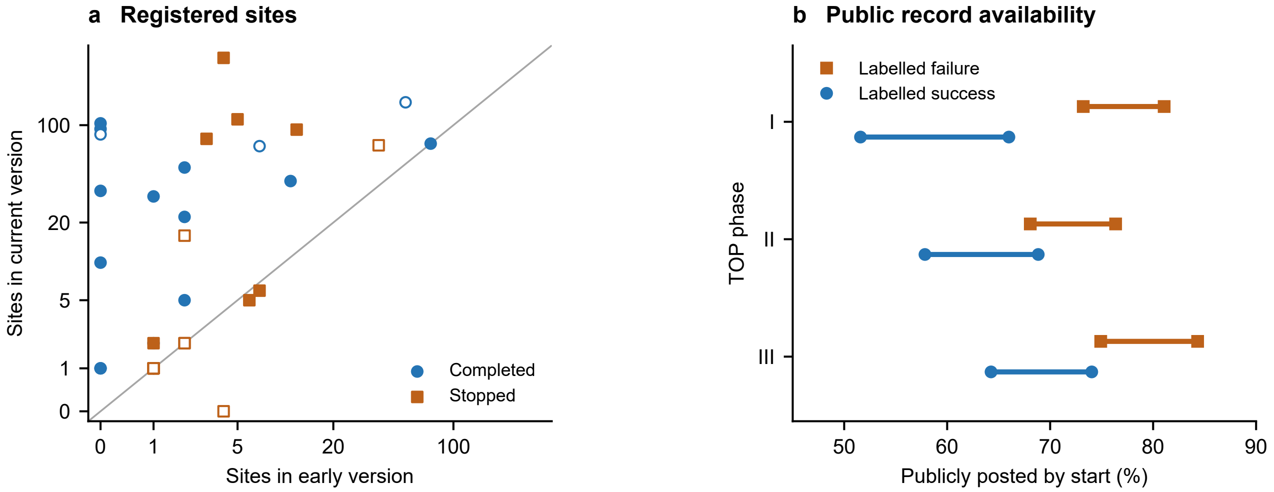


**Supplementary Figure 10. Timing of registry information.** **a**, Site counts in early and current versions of 36 records. Open symbols mark nine fallback versions dated after the recorded start. Both axes use a $\log(1 + x)$ transformation with ticks in sites. **b**, Percentages of TOP test records first publicly posted by the recorded start, stratified by benchmark label. The two endpoints allow the earliest or latest possible day for month-only start dates. The range describes date precision, not sampling uncertainty.

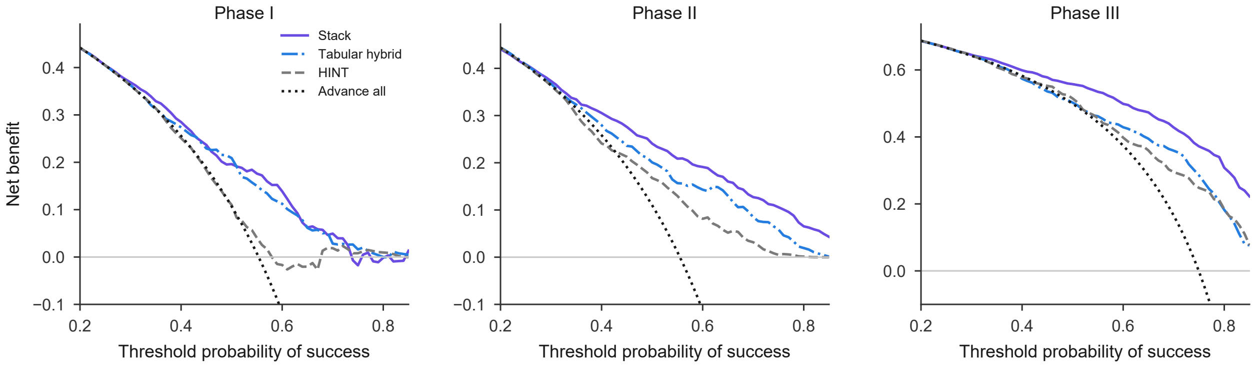


**Supplementary Figure 11. Decision curves.** Stack results use the original unfiltered fit. Net benefit of advancing trials whose predicted probability of success exceeds a threshold, for Murshid804, the tabular hybrid and HINT, compared with advancing all trials. Analyses are retrospective and hypothetical; they do not establish decision benefit.
